# Resilient R_t_ estimation during persistent reporting gaps

**DOI:** 10.64898/2026.12.19.26370766

**Authors:** Michael Whitehouse, Katelyn M. Gostic, Daniel J. McDonald, Kris V Parag

## Abstract

Real-time estimation of the time-varying reproduction number, *R*_*t*_, facilitates epidemic trend estimation. Estimating in real time whether an outbreak is increasing or decreasing is central to infectious disease surveillance but trend estimation is frequently disrupted by reporting gaps in incidence data. These gaps can leave regions without decision-critical transmissibility estimates required for enacting or relaxing interventions. Simple solutions may project the last *R*_*t*_ estimate in the affected region forward or substitute a global proxy derived from aggregated data across unaffected regions. Both discard useful information about local transmission. Sophisticated solutions may jointly model all regions at the expense of computational complexity, strong modelling assumptions and real-time utility. We propose the belief imputation filter, which embeds a data-dependent “belief distribution”, informed by concurrent incidence in other regions, which imputes missing data within a Bayesian filtering framework to provide distributions over *R*_*t*_. These estimates improve on the simple solutions without the complexity or assumptions of a joint multi-region model. Our approach is modular: it can incorporate different estimation frameworks, and it lets practitioners decide how uncertainty is propagated into the missing data. We test the method against the true estimates in regions with artificial dropout and benchmark it against simple real-time solutions, using COVID-19 data across distinct outbreak phases as an illustrative example. Forward projection performs best over short dropouts but degrades over time, while an aggregate global proxy is high-variance and unreliable. Our scheme balances these extremes, performance is robust to the choice of regions informing the imputation, and a tunable mixture of projection and imputation improves performance across all dropout durations with negligible additional computational cost. These results, obtained on COVID-19 data, support the belief imputation filter as a practical tool for maintaining situational awareness during surveillance data outages.

## 1. Introduction

Real-time situational awareness is the foundation of public health decision making. Up-to-date knowledge of local transmissibility informs decisions at both the population and the individual level. Governments and public health agencies use it to decide when to enact or relax interventions and to plan staffing, supplies and emergency resources; during the COVID-19 pandemic, for example, the UK government kept regularly updated *R*_*t*_ estimates available to the public [1]. Individuals adjust their behaviour, risk perception and choices about vaccination and masking in response to the same information. Accurate, timely information about current levels of disease circulation (burden) and about whether burden is increasing, decreasing or holding steady (trend) is therefore needed. Public health agencies routinely produce outbreak forecasts and estimates of *R*_*t*_ for situational awareness, or partner with external modellers who submit nowcasts and forecasts of epidemic trajectories and trends to forecast hubs [2], [3], [4], [5], [6].

Reporting anomalies often limit the accuracy of these forecasts and trend estimates. Reporting anomalies are unpredictable incidents that cause a temporary increase or decrease in the number of cases reported through surveillance data feeds. They are distinct from predictable, routine reporting delays, which can be corrected using nowcasting or right-truncation adjustments [4], [7], [8]. Reporting anomalies usually appear as step-like changes in the reported case data and can be classified as complete outages (reported counts drop to zero), partial outages, or step increases. Outages are typically caused by disruptions to data feeds, for example through policy changes, computer-system changes or cyberattacks. Epidemiological surveillance data originate at the facility level and may pass through many levels of aggregation across local, state or provincial, and national public health data systems. Partial outages can arise from a feed outage at the local level, or from a computational or coding issue that changes the fraction of cases recorded. Step increases can occur through facility onboarding or accidental data duplication.

Reporting anomalies are problematic because most forecasting and *R*_*t*_ estimation methods assume that observed increases or decreases in cases reflect underlying changes in disease incidence, not changes in reporting or ascertainment [2], [3]. We focus on reporting anomalies that are obvious, restricted to a specific locality in the data, and that occur at the end of the reported time series, which make it difficult to estimate current burden and trends in the affected locality. We assume these anomalies can be identified and removed from the data, which is typically feasible for complete outages or major step changes using simple quantile filtering or person-driven review. Partial outages, which are harder to detect and remove, are beyond the scope of this paper.

Once anomalies are removed from a real-time dataset, they become missing data. Common fixes project the last *R*_*t*_ estimate of the affected region forward, as in standard real-time pipelines [4], which becomes uninformative as the gap grows, or substitute a proxy derived from aggregated data in unaffected regions, which discards local information. More sophisticated approaches jointly model all regions, but at the expense of computational complexity, strong modelling assumptions, and real-time utility. Here we propose a method that uses information on disease trends in nearby localities, which we assume are unaffected by the outage, to impute the missing information during the outage. It improves on the simple fixes without the heavy computation and auxiliary data needs of joint models. We focus on *R*_*t*_ estimation within the EpiFilter framework [9], but the idea of pooling information geographically to impute missing reports could be applied in other forecasting and *R*_*t*_ estimation frameworks.

## 2. Methods

### 2.1. Renewal models

We model disease transmission at both local (region or city level) and global (nationwide or some grouping of local regions) scales using renewal models [10]. Given *p* local regions, indexed by 1:*p* = {1, …, *p*}, the incidence (number of new infections) in region *x* is *I*_*x,t*_ at time *t* (in days) and depends on past infections *I*_*x,s*<*t*_ as in Eq.(1).

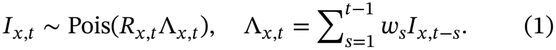

Here *R*_*x,t*_ is the time-varying instantaneous reproduction number [2] that measures the average number of new infections generated by an infectious individual in region *x* over the period that individual is infectious. The random time interval between infections is captured by *w*_*s*_, the probability that an infection is transmitted in *s* days. The generation time distribution of the disease is the set of *w*_*s*_ for all *s* and is assumed fixed across regions and time. The total infectious force is Λ_*x,t*_. We assume, as is common in real-time applications, that we do not know the interconnectivity or mobility changes among the *p* regions [11], [12]. Global transmission dynamics are defined by the total number of new infections over a subset of regions *χ* e.g. if *χ* = {1:*p*} (all regions), then *I*_*χ,t*_ = ∑_*x*∈*χ*_ *I*_*x,t*_.

Because Poisson distributions are infinitely divisible and our description is linear, *I*_*χ,t*_ conforms to the renewal model in Eq.(2) [13].

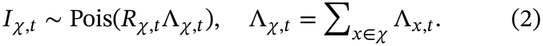

The global time-varying reproduction number is denoted *R*_*χ,t*_. In the Poisson case we can directly connect the transmission scales as 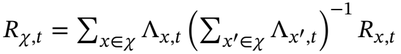. Global transmissibility is a weighted sum of the transmissibility in local regions, with weights based on relative total infectious force.

### 2.2. Bayesian filtering and smoothing of *R*_*t*_

Reproduction numbers are latent variables that must be inferred from observable infection data. For clarity here we omit spatial indexing, i.e. *R*_*t*_ ≔ *R*_⋅,*t*_. We consider a state space modelling framework in which we a priori describe this latent process evolution for *R*_*t*_ as *R*_0_ ~ *p*_0_ with Markovian prior *R*_*t*_|*R*_*t*−1_ ~ *p*(⋅|*R*_*t*−1_). The observation model in Eq.(1) generates the incidence of new infections *I*_*t*_. For *t* ≥ 1 we can apply a mean-squared error optimal filtering-smoothing framework [9] to obtain posterior distributions for *R*_*t*_.

#### Prediction step

Given the filtering distribution at time *t* − 1, *p*(*R*_*t*−1_|*I*_1:*t*−1_), the one–step predictive distribution for the current latent state *R*_*t*_ follows as Eq.(3).

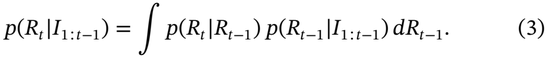

#### Update step and likelihood

The filtered posterior distribution for *R*_*t*_ uses all the information up to *t* and applies Bayes’ rule as in Eq.(4).

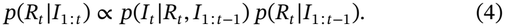

The predictive distribution for the observation *I*_*t*_ marginalises over the output of the prediction step via Eq.(5).

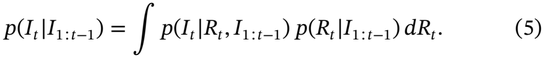

#### Smoothing

The filtering distributions *p*(*R*_*t*_|*I*_1:*t*_) are limited in the sense that they do not update past estimates (e.g., at time *t* − *τ* for some lag *τ* ≥ 1). An additional backward smoothing pass is needed to ensure all estimates are fully informed by the data up to time *t*. For *s* < *t*, consider the identities

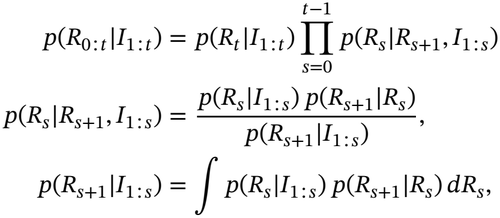

with the conventions *p*(*R*_0_|*R*_1_, *I*_1:0_) ≡ *p*(*R*_0_|*R*_1_), *p*(*R*_0_|*I*_1:0_) ≡ *p*(*R*_0_). The smoothing distributions *p*(*R*_*s*_|*I*_1:*t*_), *s* = 0, …, *t*, satisfy the so-called ‘backward’ recursion

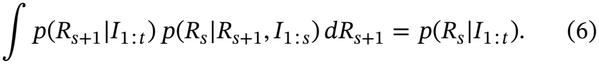

We therefore obtain posteriors conditional on all available data. This formulation is attractive in its conceptual simplicity and the widespread availability of methods for approximating the steps outlined in Eqs (3)-(6). In this paper we use the EpiFilter framework [9]. Here *R*_*t*_ is treated as the latent state of a hidden Markov model, evolving as a diffusion *R*_*t*_|*R*_*t*−1_ ~ *N*(*R*_*t*−1_, *η*^2^*R*_*t*−1_) for some noise scale which we set to *η* = 0.1 in line with [9].

EpiFilter resolves these distributions over a finite grid ℛ ≔ {*R*_min_, *R*_min_ + *δ*, …, *R*_max_} of *m* evenly spaced points for some *δ* > 0. Discrete state-space hidden Markov model recursions are used to complete the above steps [9], yielding an *m*-dimensional probability vector at each time step. Throughout this paper we set ℛ to the *m* = 1000-point grid over [0.01, 10] in line with [9]. Quantities such as the posterior mean 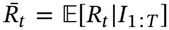 and associated credible intervals may then be computed directly from this grid.

### 2.3. Reporting gaps

The above formulations assumed all infection data were available. Frequently there are reporting gaps in which we have missing data. If there is a reporting gap in location *x* for *t* > *T*, i.e. {*I*_*x,t*_}_*t*>*T*_ are missing, then we cannot condition on the missing observations to perform the update step. One workaround is to project the last updated conditional distribution *p*(*R*_*x,T*_|*I*_*x*,1:*T*_) through the latent transition via the Markovian prior, i.e. for each day *h* ≥ 1 after the last observation at time *T* we apply the recursion in Eq.(7).

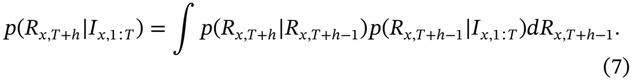

Such projections are mathematically consistent with the popular modelling paradigm described by our filtering-smoothing methods Eq.(1) with a Markovian prior *R*_*t*_|*R*_*t*−1_ ~ *p*(⋅|*R*_*t*−1_). As the dropout period increases, i.e. as *h* grows, our posterior *p*(*R*_*x,T*+*h*_|*I*_*x*,1:*T*_) will become more diffuse and uninformative due to the addition of state noise via Eq.(7) and the lack of data to update distributions.

However, if we reasonably assume regions with spatial proximity offer auxiliary information about disease dynamics in region *x*, then we can hope to leverage incidence data from surrounding regions experiencing similar dynamics to better inform our estimates of *R*_*x,t*_ [14].

This similarity in dynamics is naturally expressed as an assumption of correlation between *R*_*x,t*_ in our dropout region and other regions {*R*_*x′,t*_}_*x′*≠*x*_. This correlation is neglected in the renewal model of Section 2.1. Accounting for it would require formulating a joint model of {*R*_*x′,t*_}_*x′*∈{1:*p*}_ and *R*_1:*p,t*_|*R*_1:*p,t*−1_ ~ *p*(⋅|*R*_1:*p,t*−1_). This approach would be computationally complex and choosing a model *p*(*R*_1:*p,t*_|*R*_1:*p,t*−1_) necessitates making potentially strong assumptions on the correlation structure. Moreover, sophisticated algorithms may be needed to solve the high dimensional filtering and smoothing problem associated with estimating *p*(*R*_1:*p*,1:*t*_|*I*_1:*p*,1:*t*_)[15], [16].

We circumvent these issues by proposing an imputation-based, real-time framework that uses global information to impute the missing observations {*I*_*x,T*+*h*_}_*h*≥1_. We replace the missing data with ‘pseudo-data’ variables {*Î*_*x,T*+*h*_}_*h*≥1_ having distribution *Î*_*x,T*+*h*_ ~ *f*(⋅), which will depend on available local and global information. Here *f* represents a chosen ‘belief distribution’. We integrate over these belief variables in the update step, resulting in our belief imputation filtering approach below.

### 2.4. Belief distributions

The belief distribution *f* determines how external information from other regions is used to inform transmissibility estimates in region *x* during reporting gaps. It encodes our ‘beliefs’ about where relevant information to impute the missing data in region *x* may lie. We define a renewal model for a subset of locations *χ* ⊂ 1:*p* where *x* ∉ *χ* and use quantities associated with this model to construct *f*. Our assumption is that transmission patterns in locations *χ* will contain some information about the unobserved transmission in *x*.

The choice of *χ* could be all regions excluding *x* or some subset chosen to be defined by a notion of proximity to *x*, e.g. via geographic distance or behavioural similarity. Given the model of Eq.(2) and a prior process *R*_*χ,t*_|*R*_*χ,t*−1_ ~ *N*(*R*_*χ,t*−1_, *η*^2^*R*_*χ,t*−1_) we can then perform filtering and smoothing using EpiFilter to obtain posterior distributions for *R*_*χ,t*_. We will interpret these distributions as providing information on the ‘global’ behaviour of transmission. We use these posteriors to derive an imputation model that provides pseudo-observations to fill the reporting gaps.

#### 2.4.1. Sampling imputation belief distribution

We present a recipe for producing pseudo-observations informed by our beliefs. After completing our smoothing steps over *χ* we get *p*(*R*_*χ,t*_|*I*_*χ*,1:*T*+*h*_) for *t* = 1, …, *T* + *h* and denote the mean under this posterior with 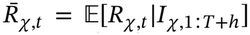. We use this global behaviour to construct pseudo-observations for the dropped-out region *x*, replacing the unobserved counts {*I*_*x,T*+*h*_}_*h*≥1_ with a ‘belief distribution’ under the Poisson observation model now outlined. Letting *Î*_*x,t*_ ≔ *I*_*x,t*_ for *t* ≤ *T*, we define for *h* ≥ 1

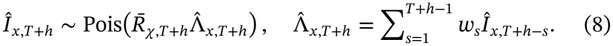

The pseudo-total infectiousness 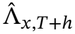 is built recursively from real data in region *x* (up to *T*) and imputed pseudo-observations from *χ* (for *T* < *t* < *T* + *h*). We then sample the pseudo-observation for *T* + *h* by embedding 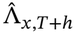 with our smoothed mean 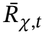 as in Eq.(8).

This formulation is motivated by i) our assumption that reproduction numbers are spatially correlated over short timescales [14], so a broader-scale or nearby proxy provides available signal. And ii) by the need to preserve the local autocorrelation in region *x* induced by the generation time distribution. Incorporating imputed counts as in Eq.(8) ensures consistency. Our Poisson sampling choice was validated over extensive experiments, but can be extended to other distributions to reflect differing levels of confidence in the imputation scheme.

Our belief-imputation scheme provides a principled mechanism for fusing local dynamics with global signal up to imputation time *T* + *h* to produce usable pseudo-observations.

### 2.5. Real-time Bayesian imputation

We present our belief imputation filter algorithm, which is the key contribution of our study. This provides a principled heuristic for filtering and estimation during periods of dropout that is suited for real-time outbreak response applications. In the Results we demonstrate, over numerous and diverse settings, that this approach offers more accurate estimates than standard alternatives and performs well against fully informed estimates if the dropout data were known.

We begin by defining *f*(*Î*_*x,T*+*h*_) as the sampling distribution associated with our pseudo-observations at time *T* + *h*, e.g. the implicit distribution of *Î*_*x,T*+*h*_ in Eq.(8). We denote the belief imputation filter with 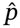, which is initialised with 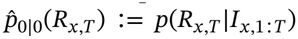, the updated distribution at the time of the last observation *T*. In general, 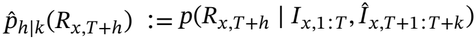 is the distribution of *R*_*x,T*+*h*_ given the local data up to *T* and pseudo-observations up to *T* +*k*. For *h* ≥ 1 we then perform the following pseudo-filtering scheme.

**Pseudo-prediction step:** project 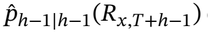 distribution through the prior Markovian evolution step in a manner similar to Eq.(3).

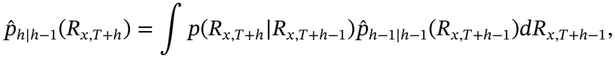

**Pseudo-update step:** we then replace the true observations *I*_*x,T*+*h*_ in Eq.(4) with pseudo-observation *Î*_*x,T*+*h*_ and marginalise with respect to the belief distribution *f*(*Î*_*x,T*+*h*_).

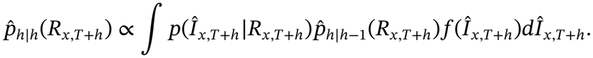

In practice at inference time we can perform the pseudo-update step via Monte Carlo: drawing *Î*_*x,T*+1_, *Î*_*x,T*+2_, … sequentially from Eq.(8) yields a sample path of pseudo-observations, which we pass through EpiFilter to give a sample from the induced distribution *p*(*R*_*x,T*+*h*_|*Î*_*x*,1:*T*+*h*_) under Eq.(4). Repeating this process and averaging yields a Monte Carlo approximation to **Pseudo-update** distributions over *R*_*x,T*+*h*_, combining local information up to time *T* with global information beyond *T*. In our experiments we find using 100 samples provides a stable estimate. Section 3.2 presents the full belief imputation filter algorithm as implemented in our experiments. We note that this methodology is plug and play, with the possibility of alternative sampling schemes and filtering methods.

### 2.6. Benchmark dropout approaches

We considered two naive but reasonable heuristics as benchmarks that reflect how reporting gaps can be handled. The first applies local projections from the last estimate of *R*_*x,t*_. We term this the ‘projection’ approach. It assumes stable transmission over the dropout period but uncertainty grows with time. This approach has been used, e.g., in the context of reporting delays [8]. The second treats global estimates of *R*_*χ,t*_ as a proxy for the unobserved local transmission. This assumes that a sufficiently defined average over other locations is informative. This approach is implicit when studies use global parameters to inform local estimates and has been applied [17], [18].

#### Estimation methods

For each dropout length *h* = 1, …, 10, we compute 3 proxies for *p*(*R*_*x,T*+*h*_|⋅) defined as follows:

1. **Projection**: *p*(*R*_*x,T*+*h*_|*I*_*x*,1:*T*_), forward projection via Eq.(7) without imputation.
2. **Global**: *p*(*R*_*χ,T*+*h*_|*I*_*χ*,1:*T*+*h*_) with *χ* equal to all non-dropout regions, denoted {1:*p*}^*\x*^, constituting the aggregate *R*_*t*_ across non-dropout regions.
3. **Imputation**: 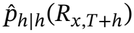, our belief imputation filter using pseudo-observations informed by {*I*_*x′,T*+*h*_}_*x′*∈*χ*_.

Each of the methods is performed using EpiFilter [9] methodology with the generation time distribution for COVID-19 (mean of ≈ 6.5 days) sourced from [19].

### 2.7. Evaluation metrics

For benchmarking, we assume that we have access to the ‘missing’ data {*I*_*x,T*+1:*T*+*h*_}_*h*≥1_. In our experiments we achieve this by artificially removing data to emulate periods of dropout. Firstly we define the idealised method: **True**: *p*(*R*_*x,T*+*h*_|*I*_*x*,1:*T*+*h*_). This is the filtering distribution using the held-out data for region *x* and serves as the ‘ground truth’ or ‘gold standard’.

#### 2.7.1. Comparing distributions for dropout estimates

We compare a method’s distribution *p*_method_(*R*_*x,T*+*h*_) against the ground truth *p*_true_(*R*_*x,T*+*h*_) ≔ *p*(*R*_*x,T*+*h*_|*I*_*x*,1:*T*+*h*_) with both evaluated on the grid ℛ introduced earlier. The corresponding cumulative probabilities *F*_true_(*r*) = ∑_*r*′∈ℛ, *r*′≤*r*_ *p*_true_(*r*′) and *F*_method_(*r*) are defined analogously.

The Cramér distance *d*_C_ [20] in Eq.(9) compares these cumulative probabilities across all quantiles.

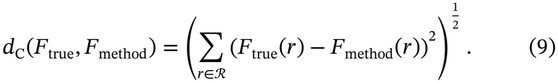

Unlike point-estimate metrics, *d*_*C*_ is a proper distance metric and penalises methods that have miscalibrated uncertainty even if they recover the correct central estimate.

#### 2.7.2. Predictive likelihoods over dropout periods

Given the model in Eq.(1) and the held-out incidence data (the ground truth) *I*_*x*,1:*T*+*h*_ for *h* = 1, …, 10, the predictive likelihood at time *T* +*h* for distribution *p*_method_(⋅) is in Eq.(10).

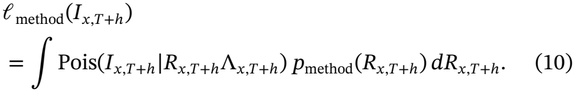

As a gold standard we use the predictive likelihood under *p*_truepred_(*R*_*x,T*+*h*_) ≔ *p*(*R*_*x,T*+*h*_|*I*_*x*,1:*T*+*h*−1_), computed as in Eq.(3) via EpiFilter, which we label Held-out in the figures of Section 3. This is a proper scoring rule [21] and so a true likelihood will, on average, outperform any competing likelihood. While we can never know the true distribution of our real-world observed data, the widespread and effective use of the renewal model makes it a suitable benchmark choice.

## 3. Results

### 3.1. Datasets

Genuine outages rarely come with a known ground truth, so we use datasets with artificial data loss, which lets us demonstrate proof of concept against fully observed data. As an illustrative example we examine empirical COVID-19 datasets from 2021. The method itself is not specific to COVID-19: it applies to any outbreak in which *R*_*t*_ can be estimated from incident case counts under the renewal model of Section 2.1, requiring only a generation time distribution for the pathogen and concurrent incidence from other regions for the imputation. Our specific findings, however, such as how the methods compare across dropout lengths and which belief sets perform best, should be understood as specific to COVID-19 and to the generation time and data used here. A practitioner can repeat the same analysis pipeline for the disease and data of interest. The three datasets, described below, each represent a distinct epidemiological context with differing scale, timing and spatial composition. We apply a 7-day rolling mean to the counts in each dataset to account for day-of-the-week reporting biases.

**Texas Counties (USA)**. The Texas dataset [22] comprises daily incidence counts from the *p* = 10 counties with the highest cumulative case burden in the period 1st of April to 31st of December. **Quebec Health Regions (Canada)**. The Quebec dataset [23] consists of daily incidence counts aggregated by *p* = 16 health regions during the period 1st of January to 10th of November. **Israel Cities**. The Israel dataset [24] comprises daily incidence counts from *p* = 19 cities obtained from municipal-level surveillance reports. The full dataset comprises city stratified daily incidence from 17th of April to the 30th of November.

### 3.2. Algorithm

The belief imputation filter, which combines the belief distribution of Section 2.4.1 with the methodology described in Section 2.5 is presented in Algorithm 1.

#### Algorithm 1

Belief Imputation Filter

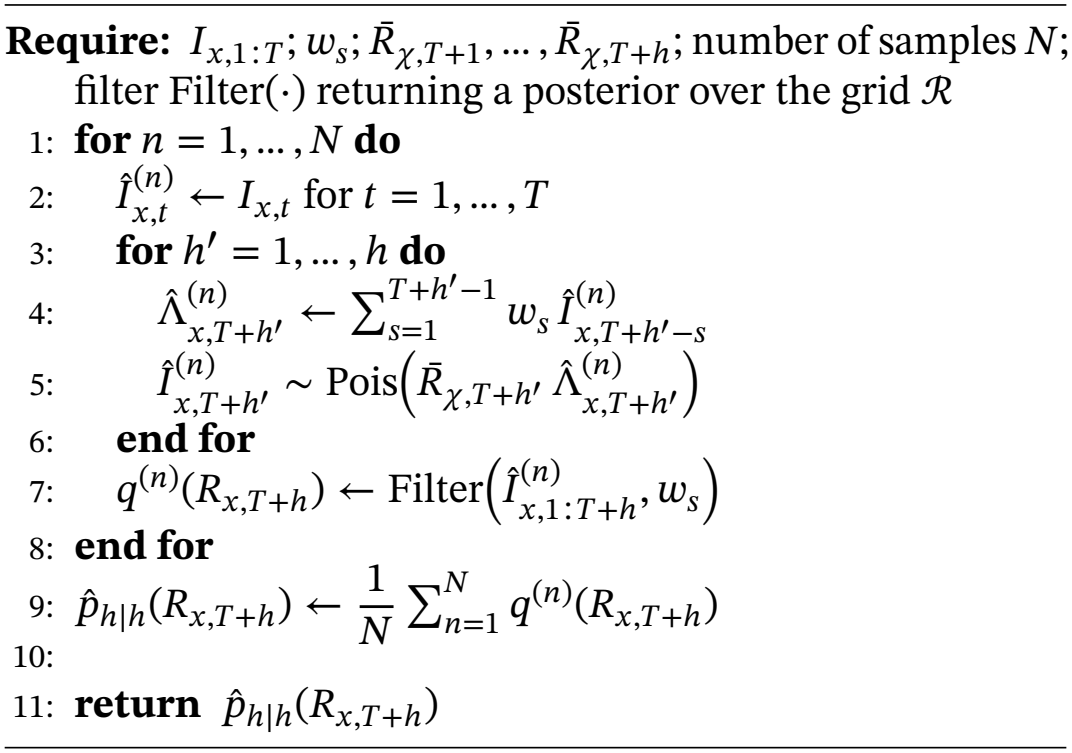

In line 7 the operation Filter(⋅) returns an approximation to the filtering distribution 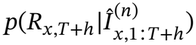. We set 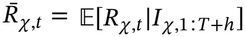 as in Section 2.4.1. In all examples of this paper the approximation is performed using EpiFilter methodology [9].

In principle one could perform smoothing operations with a backwards pass [9] starting with the last pseudo-updated distribution. However, in this article we focus on real-time imputation, rather than retrospective analysis, and leave pseudo-smoothing approaches to future work.

### 3.3. Imputation balances local and global proxies

#### 3.3.1. Experimental setup

We consider the problem of producing estimates of *R*_*x,t*_ during data dropout periods in unfolding epidemics. We examine the performance of our proposed belief imputation filter against idealised estimates that have the dropout data available and two sensible baseline schemes that may be applied to resolve real-time reporting gaps in the absence of imputation models. We assume complete observation of incidence across all *p* regions for an initial period *t* = 1, …, *T*. We then create artificial reporting gaps of increasing duration (*h* = 1, …, 10 days) in our study region *x*, by excluding its incidence data 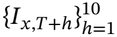 from all estimation and imputation methods. During the dropout period, incidence data from all other regions 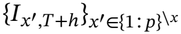 remain available. The withheld observations serve solely to compute idealised posteriors and likelihoods for comparison.

#### 3.3.2. Understanding dropout in a single location

We initially examine a single dropout problem on the Israel cities dataset beginning on the 12th August. After 15 days we simulate dropout in a single region for 10 days. Figure 1(a) illustrates the dropout paradigm. We plot incidence of the affected dropout region *x* in red alongside remaining regions in blue. The incidence of *x* becomes dashed during the dropout period. For each dropout time *h* = 1, …, 10 we apply all 3 methods along with the idealised truth and plot the resulting posterior densities for *h* = 1, …, 10 as individual panels (Figure 1(b)).

**Figure 1.**
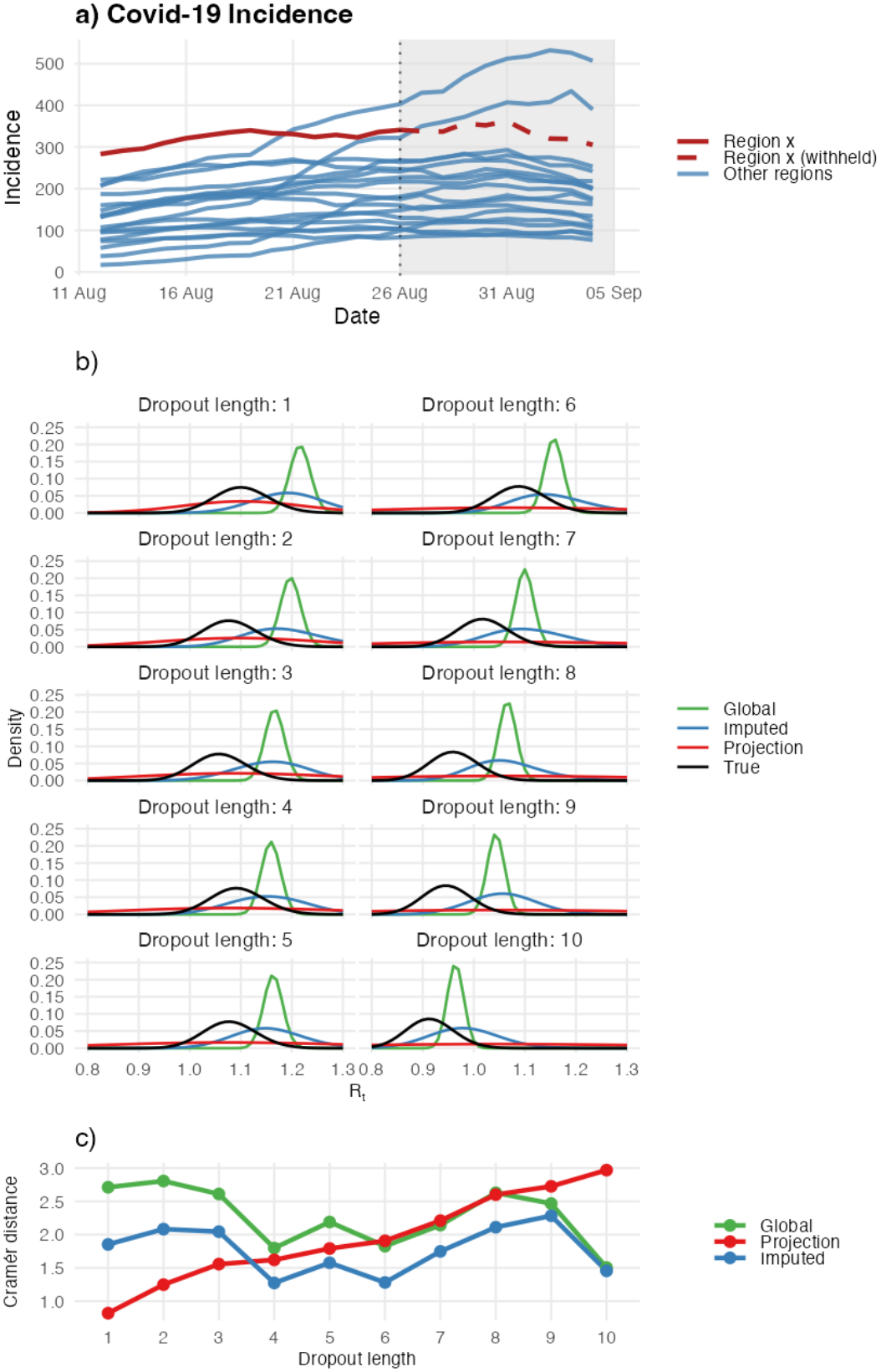
Panel a) shows COVID-19 incidence in Israel stratified by municipality; time 0 corresponds to 12th of August. The red line corresponds to incidence in the location experiencing data loss *x*, the blue lines correspond to incidence in all other regions. The dropout period begins at time 15; we assume we do not observe incidence corresponding to the red dashed line. Panel b) presents density plots for *R*_*x,T*+*h*_ for *h* = 1, …, 10 dropout time points. In black we plot the idealised ‘true’ distribution calculated using the held-out dropout data *I*_*x*,1:*T*+*h*_. Projection (red), naive forward projection via Eq. (7) without new observations. Imputation (blue), our proposed belief imputation filter incorporating pseudo-observations derived from the remaining non-dropout regions set *χ* = {1:*p*}^*\x*^ up to time *T* + *h* as described in Section 2.5. Global (green), the estimate derived from data aggregated over non-dropout regions *χ* used as a direct proxy. Panel c) presents Cramér distances between the ‘true’ distribution and the 3 competing methods at each time point *h* = 1, …, 10 (lower is better).

We observe intrinsic pitfalls in the two naive baselines. The projection method quickly becomes diffuse and uninformative since it is no longer updated, while the global method is overconfident and off-target since it mostly tracks global counts. Our imputation combines both local and global information to provide a trade-off between the bias and variance of these extremes. This is visible from the mode and variance of the posterior densities in Figure 1(b).

In Figure 1(c) we plot the Cramér distance between each of the 3 proxies and the idealised ‘true’ posterior over the dropout period. In the early phase of dropout *h* ≤ 3 the simple projection has the smallest distance, i.e. is most accurate. This is expected as changing transmission takes time to set in. As the dropout length increases we progressively see the benefits of imputation as transmission changes. Global information from other regions helps track these changes. As dropout grows larger than the mean generation time of COVID-19 *h* ≳ 6.5, our imputation relies more on the global information and its performance, while improved, tracks this external pattern.

Figure 2 confirms the trends in Figure 1 but from the perspective of likelihood performance, which provides a predictive assessment of our methods in terms of real-world observables, i.e. the held-out *I*_*x,T*+*h*_. The projection method again performs strongly initially but its likelihood values taper as *h* increases. The high-variance nature of the global method is also clear, with excellent performance at some *h* and poor performance at others. At *h* = 4, 6, 10 it outperforms even the gold standard predictive likelihood, but is considerably worse at *h* = 1, 2, 3, 8.

**Figure 2.**
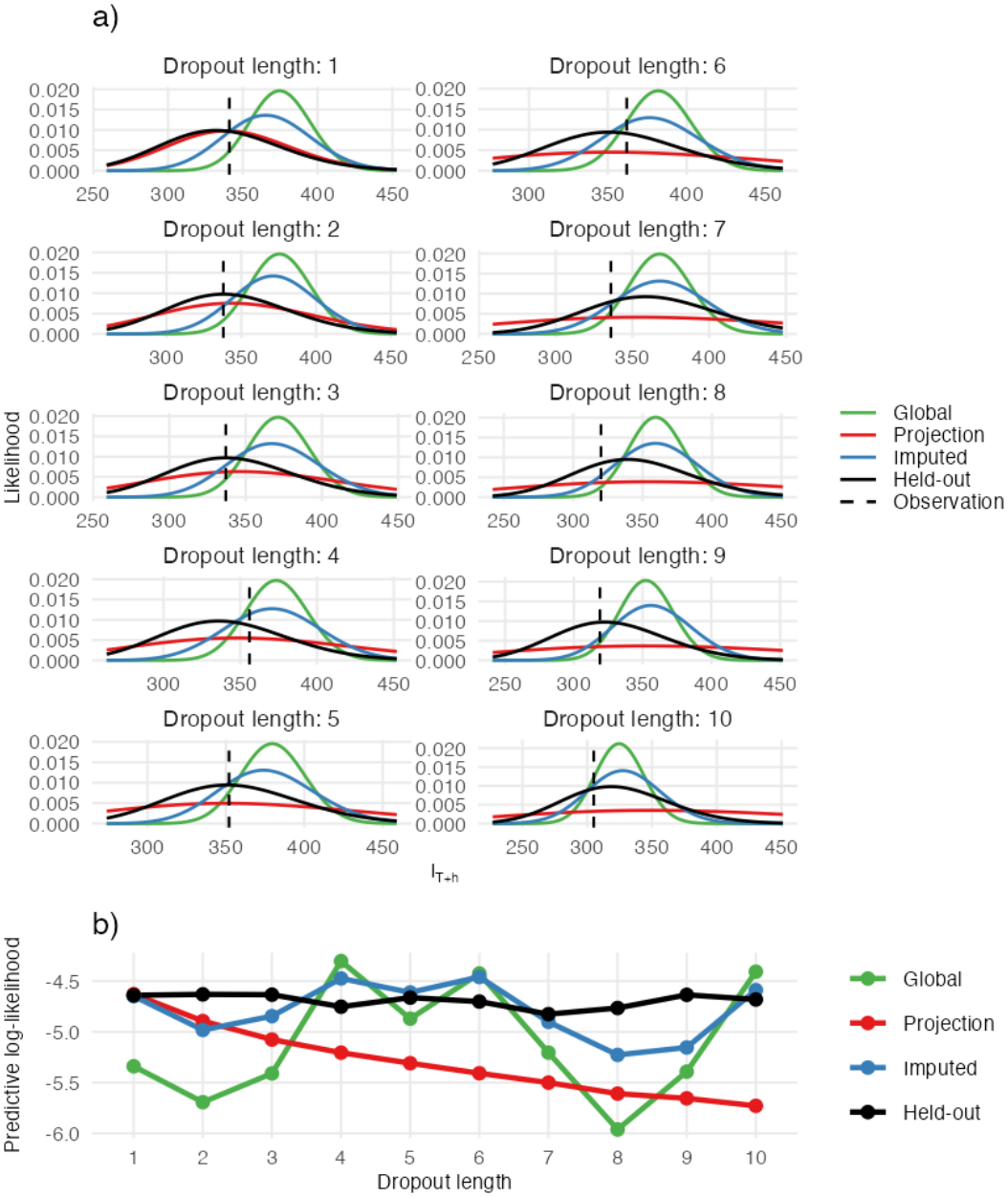
Evaluation of the experiment presented in figure 1 by predictive likelihood (higher is better). Two columns in panel a) present likelihoods over incidence counts for the *h* = 1, …, 10 dropout time points calculated as per Eq.(10) for each method, with a vertical dashed line to indicate the true held-out observation *I*_*x,T*+*h*_. Panel b) presents likelihood scores (higher is better) for each method for *h* = 1, …, 10 with additional ‘held-out’ method, the predictive likelihood calculated under the natural renewal model using the true ‘held-out’ incidence *I*_*x*,1:*T*+*h*_.

Our imputation method again balances these behaviours, consistently outperforming at least one of the baselines at every point. As expected the gold standard likelihood performs best on 7 out of 10 time points. It is not uniformly the highest because over a single example there will be points where by chance the global approach is better. Over both analyses, we conclude that the belief-imputation method offers a meaningful bias-variance trade-off by combining information sources that individually can perform poorly. We next expand our performance analyses to cover a range of epidemiological contexts.

#### 3.3.3. Resolving dropout across epidemiological contexts

We characterise the robustness of our imputation procedure across different contexts. We repeat the analysis of the previous Section across all locations in the Israel dataset and assess performance across each of the *p* = 19 cities. For each analysis a different city is our study region with dropout (i.e., region *x*), capturing the range of behaviours that could constitute reporting gaps in this dataset. Figure 3(a) presents boxplots summarising Cramér distances for each of the 3 dropout methods across every city for each dropout time *h*.

**Figure 3.**
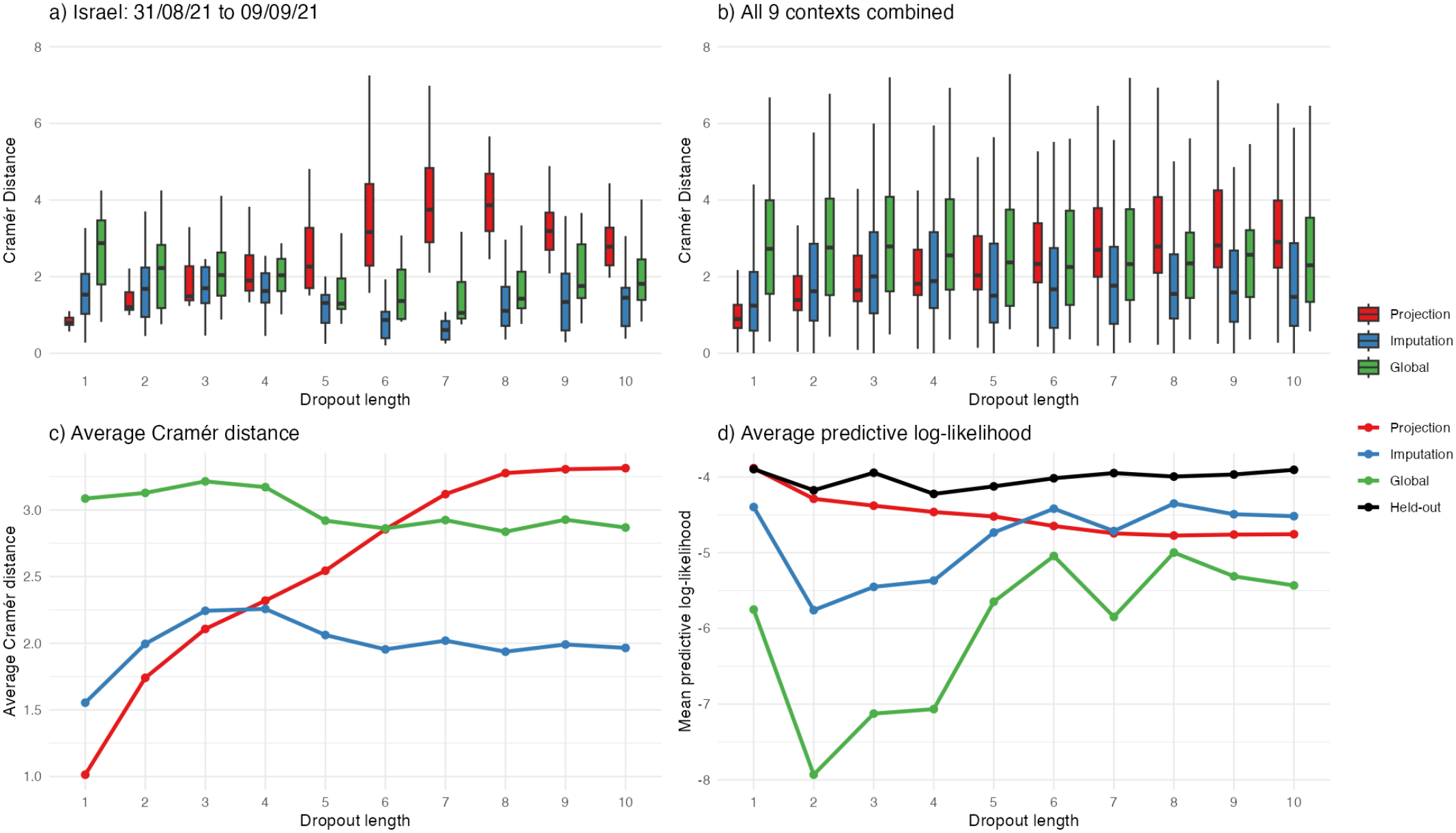
Panels (a-b) present box plot summaries of Cramér distances (lower is better) between estimated and ground truth posterior distributions across all regions, for dropout lengths *h* = 1, …, 10 days. Data are COVID-19 case incidence in 2021. Panel (a) shows a single context: the Israel dataset [24] beginning 31st August with *p* = 19, each box representing the distribution of Cramér distances (lower is better) across *p* dropout experiments (one per region), with boxes showing median, interquartile range, and whiskers extending to 95% quantiles. Panel (b) pools all 9 region-time-period contexts (3 time periods × 3 datasets: Quebec [23], Israel [24], Texas [22]), totalling 135 region-dropout scenarios, summarised in the same manner. There are 3 estimation methods compared throughout: Projection (red), naive forward projection via Eq.(7) without new observations. Imputation (blue), our proposed belief imputation filter incorporating pseudo-observations derived from the remaining non-dropout regions set *χ* = {1:*p*}^*\x*^ up to time *T* + *h* as described in Section 2.5. Global (green), the estimate derived from data aggregated over non-dropout regions *χ* used as a direct proxy. Panel (c) presents the mean Cramér distance averaged across all 135 region-dropout scenarios as a function of dropout length. Panel (d) presents the corresponding mean predictive log-likelihood (Section 2.7.2, higher is better), averaged across the same 135 scenarios, with the addition of the Held-out (black) gold-standard benchmark – the predictive likelihood attainable under the idealised filtering distribution fit to the true, complete data – and with the Mixture method excluded.

Initially, the projection method performs well on average because short-term behaviour correlates with the last estimate before the reporting gap. For dropout periods of *h* ≥ 2, our imputation method performs best on average as it becomes important to include updated information with time. The global proxy has better accuracy than the naive projection for *h* ≥ 6 reflecting the value of updated information, but is consistently worse and has higher variance among regions (a wide interquartile range) than our imputation.

To further interrogate the robustness of our imputation belief filter framework across different contexts we repeated the above investigation across a range of examples from our 3 datasets. For each, we ran dropout experiments at 3 different time periods, resulting in 135 replications of the analysis in Figure 1. The periods were chosen to reflect a range of epidemic phases (growing, steady, and declining) and are non-overlapping within each location. Details of each context and period can be found in the supplementary materials.

We present boxplots summarising results for the full 9 datasets in Figure 3(b), disaggregated boxplots for the remaining 8 contexts can be found in the supplementary materials. In Figure 3(b) we see a clearer illustration of the behaviour exhibited in figure 3(a), with the projection method initially performing well but degrading over larger dropout lengths, while the global method eventually performs reasonable but, as detailed in Table 1 of the supplementary materials, the performance is highly variable in comparison. For *h* > 3 the imputation belief filter outperforms both baselines on average. We confirm this in figure 3(c), which summarises the full suite of 135 experiments across the 9 contexts, plotting the mean Cramér distance. The average behaviour validates the added value of our imputation method over both baselines at all dropout times beyond the initial value.

Figure 3(d) presents the likelihood based evaluation for the same experiment. As expected, the gold standard uniformly dominates over all dropout lengths *h* when averaged over the total of 135 examples. The high-variance behaviour of the global method leads to its average performance being well below the competing methods. This reflects a structural asymmetry between the two metrics: likelihood scores the probability mass placed on the single realised count and is unbounded below, whereas the Cramér distance is a bounded comparison of cumulative distribution shape. A confident but biased posterior, such as the global method, can therefore produce very unlikely predictions while registering only a relatively less dramatic discrepancy under the Cramér distance. Again, the local projection dominates for low *h*, by this metric for even longer than the Cramér distance metric, with our imputation surpassing only for *h* > 5.

The domination of the local projection method for low values of *h* suggests that our simple imputation can be improved upon. The next section suggests modifications with the aim to achieve better performance.

### 3.4. Evaluating choices for the belief set *χ*

#### 3.4.1. Geographical and transmissibility based belief sets

Our belief set until now has comprised all regions with data *χ* during the dropout period in our study region *x*. However, we may reason that only nearby regions to *x* under some definition of nearness are informative. Reducing *χ* to only include these informative regions, i.e. changing the belief set in our algorithm, may be expected to improve imputation performance. We test this hypothesis under two reasonable assumptions.

We define this belief set in two ways. Firstly, we define the set according to geography, taking *χ* to be the *k* regions nearest to *x* in Euclidean distance between coordinates, i.e. the *k* regions *y* with smallest 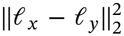 where *l*_*x′*_ is the longitude-latitude of location *x*′. We refer to this choice as the **geographic** method. Secondly, we consider regions that historically had similar local reproduction numbers *R*_*y,t*_ to that in *x* prior to dropout at *T*. Suppose we have obtained 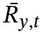 for each *y* ∈ 1:*p* and *t* ≤ *T*, and fix a historical window length starting at *t*\* ≤ *T*. We take *χ* to be the *k* regions whose recent trajectory is closest to *x*’s own, i.e. the *k* regions *y* with smallest 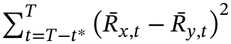. We refer to this choice as the **historical** method.

#### 3.4.2. Performance of reasonable belief sets

We assess imputation accuracy for both geographic and transmissibility *χ* belief sets over the same suite of 135 experiments from Section 3.3.3 in Figure 4. We consider subset size *k* = 5 for both methods and set *t*\* = 5. Figure 4 presents a comparison of our imputation method 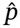 computed using *χ* = {1:*p*}^*\x*^, which we call the full imputation. We tested sensitivity to the choice of *k* and *t*\* through examples presented in the supplementary materials; we found the conclusions here to be robust to these choices.

**Figure 4.**
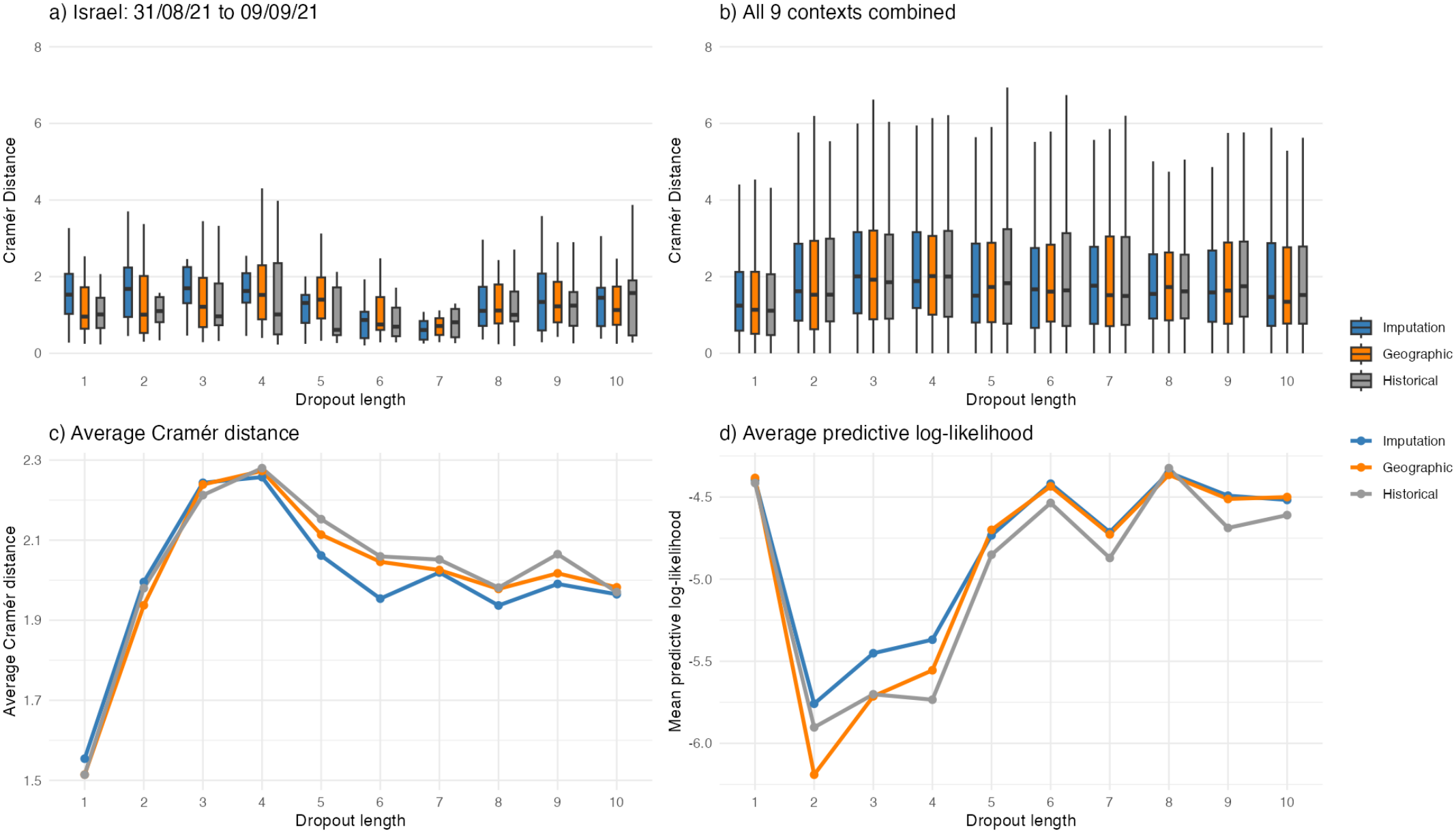
Panels (a-b) show box plots of Cramér distance (lower is better) across dropout lengths *h* = 1, …, 10, comparing Imputation, Geographic (the *k*-nearest-neighbour proxy by geographic distance), and Historical (the *k*-nearest-neighbour proxy by recent *R*_*t*_ dynamics; Section 3.4). Panel (a): Israel dataset [24] (*p* = 19 regions); panel (b): all 9 contexts pooled (135 region-dropout scenarios). Panels (c-d) show the corresponding mean Cramér distance and mean predictive log-likelihood (higher is better) (Section 2.7.2) across all 135 scenarios.

Figure 4 presents boxplot summaries of Cramér distances for each of the 3 imputation variants across dropout lengths *h* = 1, …, 10 in the same format as Figure 3. The results reveal a broadly consistent picture across contexts: the different belief sets perform similarly, particularly at short dropout lengths, with no single selection approach dominating uniformly. At longer dropout lengths (*h* ≥ 5), we observe modest but inconsistent differences between methods, with the historical and geographic approaches occasionally matching or marginally outperforming full imputation in certain contexts. This advantage is not reliably sustained across datasets.

The average behaviour in panel (c) confirms that no subset selection strategy provides a systematic improvement over using all available regions with the original Imputation method exhibiting slightly stronger performance. Panel (d) presents the predictive likelihood metric assessment. Again we see little difference between methods, though, interestingly, the original Imputation method has slightly weaker performance in comparison. These findings suggest that, while the choice of *χ* can in principle affect performance, the imputation framework is broadly robust to this choice. The simplicity of using all available regions therefore remains an attractive default, avoiding the need to specify additional hyperparameters such as *k* or *t*\* without meaningful loss of performance.

### 3.5. Mixing local projections and imputations

In the experiments of Section 3 we saw that for low dropout *h* the local projection method achieved superior performance over our imputation method. In this section we propose to leverage this by modelling a proxy distribution of *R*_*x,T*+*h*_ as a linearly interpolating mixture of the projection and imputation methods, which we now describe formally. Given parameters *α*_0_, *α*_1_ ∈ [0, 1] and *h*^⋆^ ∈ 1:10, we define *p*_mix_(⋅) as:

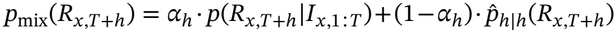

where *α*_*h*_ = *α*_0_ + (*α*_1_ − *α*_0_)*h*/*h*^⋆^ for *h* ≤ *h*^⋆^ and *α*_*h*_ = *α*_1_ for *h* ≥ *h*^⋆^. That is, assuming *α*_1_ ≤ *α*_0_, as the dropout length grows, the mixture shifts weight away from Projection and toward Imputation. At *h* = 0 the mixture is proportion *α*_0_ projection and 1 − *α*_0_ imputation, the interpolation then saturating once hitting the interpolation horizon *h* ≥ *h*^⋆^ where the proportions are *α*_1_ projection and 1 − *α*_1_ imputation. A full interpolation over the course of 1 week (≈ generation time mean) corresponds to setting *α*_0_ = 1, *α*_1_ = 0 and *h*^⋆^ = 7.

The mixture method with this parameter setting evaluated on our core set of experiments is presented in Figure 5. Both Cramér distance (Figure 5(c)) and predictive likelihood (Figure 5(d)) metrics exhibit how the mixture approach ameliorates performance issues at low dropout lengths *h*, even when *α*_0_, *α*_1_, and *h*^⋆^ are chosen heuristically without proper tuning. We see that for low *h* values the mixture out-performs both the projection and imputation methods for both metrics. As *h* increases the performance falls in line with the standard imputation method, finally matching imputation when *h* = *h*^⋆^ = 7.

**Figure 5.**
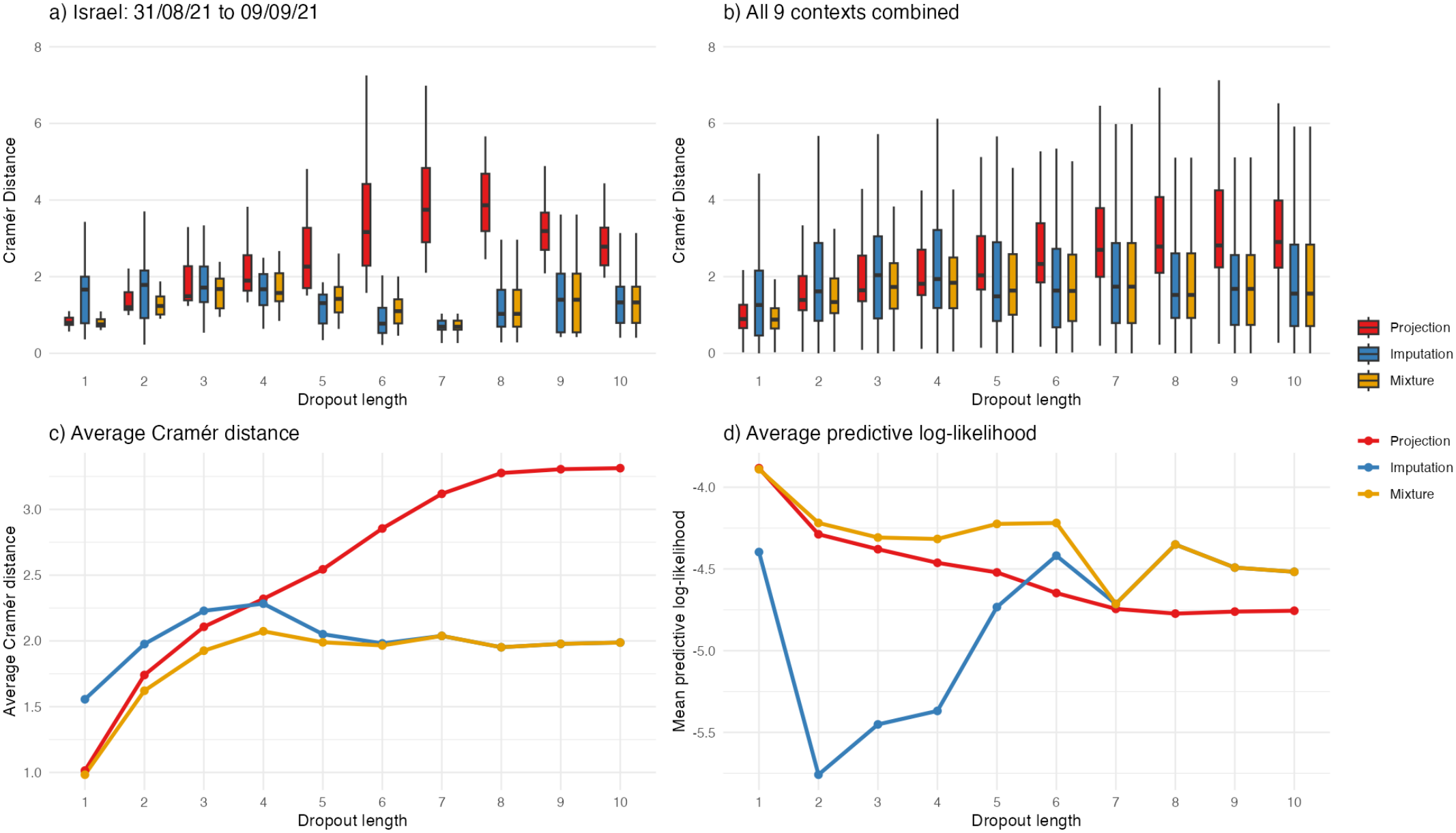
Panels (a-b) show box plots of Cramér distance (lower is better) across dropout lengths *h* = 1, …, 10, comparing Projection, Imputation, and the Mixture method of Section 3.5 with *α*_0_ = 1, *α*_1_ = 0, *h*^⋆^ = 7. Panel (a): Israel dataset [24] (*p* = 19 regions); panel (b): all 9 contexts pooled (135 region-dropout scenarios). Panels (c-d) show the corresponding mean Cramér distance and mean predictive log-likelihood (Section 2.7.2, higher is better) across all 135 scenarios.

#### 3.5.1. Tuning mixture parameters

A natural question is whether the mixture parameters *α*_0_, *α*_1_, and *h*^⋆^ from above can be tuned. Here we propose a practical and principled method for achieving this in a real-time modelling scenario. We assume that we have earlier data on the same outbreak we can use to perform the tuning. We consider the problem of producing *R*_*x,T*+*h*_ distributions for the (chronologically) last context dropout window of the 9 we have considered in this paper, which we call the ‘test’ set. This window sits in the Texas dataset, giving us 10 locations to test on. We tune the parameters *α*_0_, *α*_1_, and *h*^⋆^ on the chronologically preceding 8 contexts, which we call the ‘train’ set.

We repeat this tuning procedure once under each of our two evaluation metrics, in both cases constructing the Mixture by blending the underlying *R*_*t*_ distributions of Projection and Imputation directly, rather than blending a scalar summary of their performance. The parameter space (*α*_0_, *α*_1_) covers a unit grid with resolution 0.05, with *h*^⋆^ ∈ {1, 2, …, 10}, and we select the parameters that respectively minimise (Cramér distance) or maximise (predictive likelihood) the total train-set score, aggregated across *h* = 1, …, 10. We use Eq.(9) and (10) to compute the Cramér distance and predictive likelihood, respectively. This gives tuned parameters *α*_0_ = 0.90, *α*_1_ = 0.15, *h*^⋆^ = 7 and *α*_0_ = 0.95, *α*_1_ = 0.15, *h*^⋆^ = 6. We see close agreement between tuning regimes, suggesting a robustness of the mixture procedure to objective function choice alongside its ability to produce a strongly performing method under both metrics.

Figure 6 presents the average test-set performance of each tuned mixture for *h* = 1, …, 10 under both tuning objective functions. Panel (a) shows the Cramér distance-based tuning result, alongside projection, standard imputation and global methods. Panel (b) shows the likelihood-based tuning result, alongside the held-out gold standard, projection, imputation and global methods. Under the predictive likelihood objective, the tuned mixture performs best out of the competing methods at 9 of 10 dropout lengths, exceeded only by standard imputation at *h* = 6. The held-out gold standard performs best at 8 of 10 time points as expected, with the 2 exceptions unsurprising given the modest test set size of 10. Under the Cramér distance minimisation objective, the tuned mixture performs best at 7 of 10 dropout lengths and attains the lowest total Cramér distance summed across all *h* and test locations. These results provide evidence that the mixture, together with this real-time tuning procedure, is a practical way to impute *R*_*t*_ distributions during reporting gaps.

**Figure 6.**
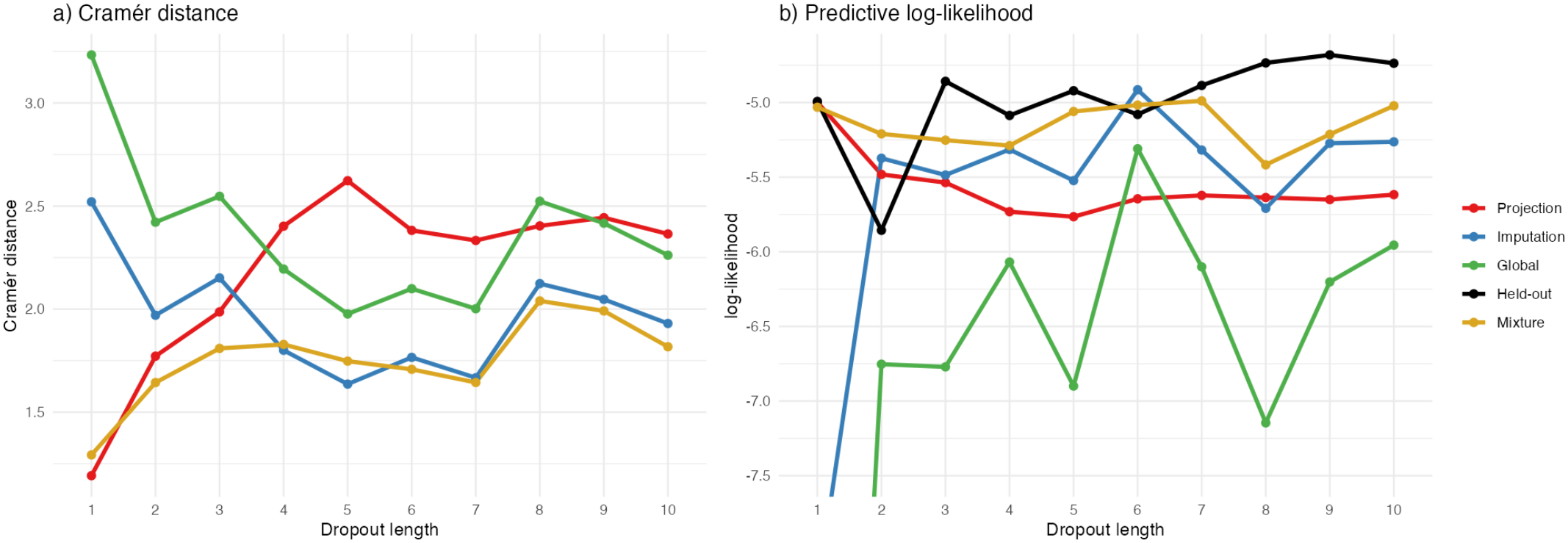
Test-set performance of the tuned Mixture across dropout length *h*. Tuned according to (a) mean Cramér distance (lower is better) and (b) mean predictive log-likelihood (higher is better). We plot previous methods on these panels for comparison.

### 3.6. Uncertainty and outbreak phases

The imputation and mixture procedures are modular, and the choices made within them determine how uncertainty propagates to the resulting *R*_*x,T*+*h*_ distributions. We consider three options, ordered from the most to the least uncertainty carried through: a tuned mixture, as in Section 3.5.1; belief imputation, as in Section 2.5; and point imputation, which uses an atomic belief distribution located at the mean 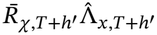 of the Poisson draw in line 5 of Algorithm 1, rounded to the nearest integer. The resulting *R*_*t*_ distribution omits the variance contributed by uncertainty over the unobserved counts. We present these not as competing estimators, but as settings of a subjective choice: a practitioner who needs conservative intervals can choose the Mixture, and one who trusts the imputation and wants sharper intervals can move towards point imputation.

We further explore the behaviour of these options on periods representing different outbreak phases: increasing, inflecting and declining, taken from the Quebec dataset (see Supplementary Figure 14). The Mixture parameters are tuned on five chronologically earlier Quebec windows, giving *α*_0_ = 1, *α*_1_ = 0, *h*^⋆^ = 5 in the example below. Figure 7 shows the three options for a single health region in each phase. In all nine panels for this example the held-out estimate lies within the interval at every dropout step, and the central estimates of the three options are similar. The choice changes the reported uncertainty more so than the reported trajectory. Pooling this over the 5 largest regions (see Supplementary materials), phases, and dropout steps, the held-out *R*_*t*_ lies within the 90% interval at 90%, 87% and 79% of steps for the Mixture, belief imputation and point imputation respectively. The Mixture empirically captures the idealised distribution mean, whereas point imputation under-covers.

**Figure 7.**
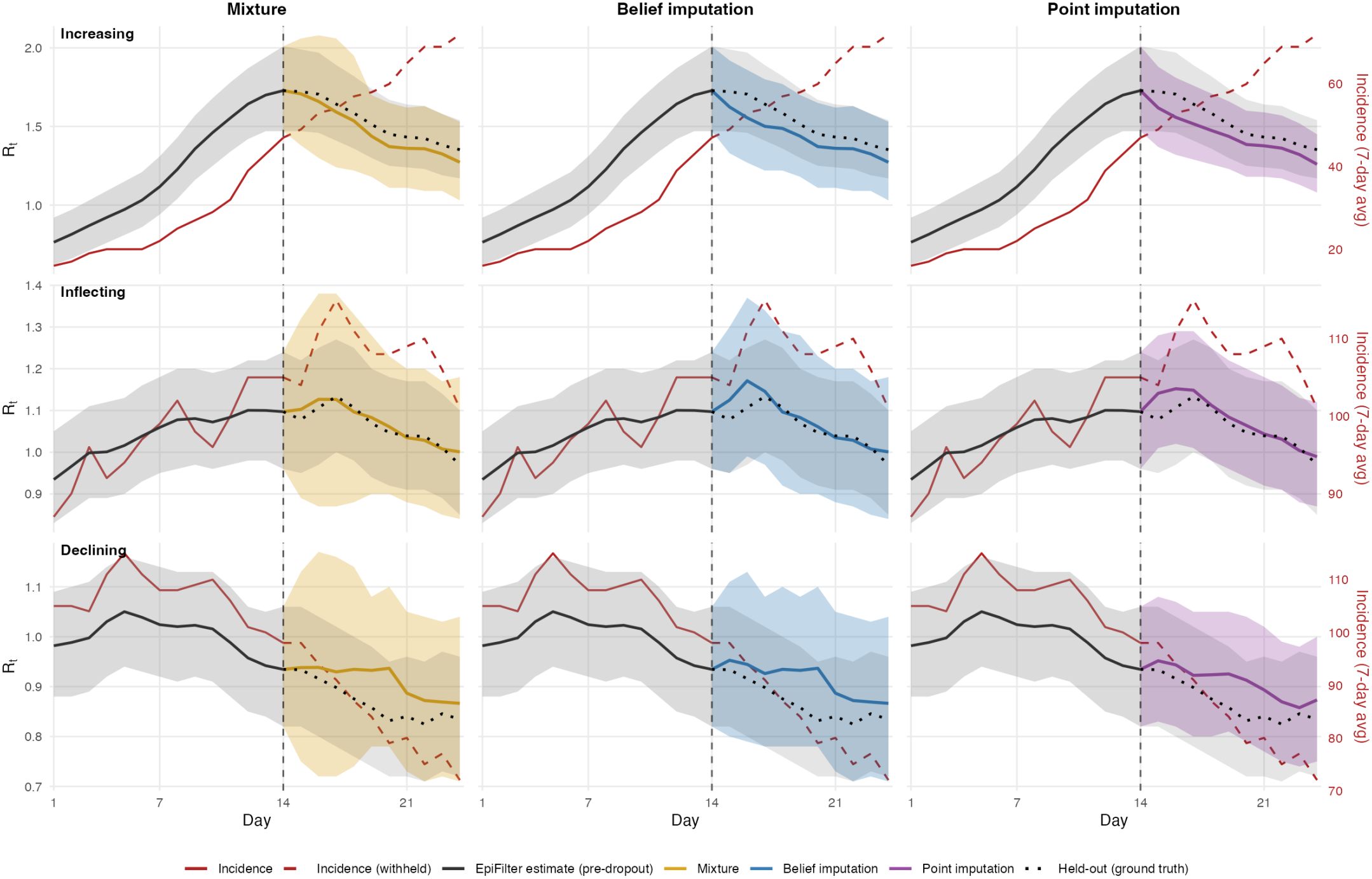
*R*_*t*_ estimates for health region 2416 (Quebec) under three ways of carrying uncertainty through the imputation (columns: tuned mixture, belief imputation, point imputation) in increasing, inflecting and declining outbreak phases (rows). Days are indexed relative to the plotted window: days 1–14 are the last 2 weeks observed before dropout and days 15–24 the ten days of dropout, which begins after the dashed line. Grey: EpiFilter estimate (mean, 90% CrI) before dropout; coloured: estimate during dropout (mean, 90% interval); dotted black line with grey shading: held-out ground truth (mean, 90% interval). Red: local incidence on the right axis, dashed once withheld. The *R*_*t*_ axis is shared across columns within each row, and the incidence axis has a separate scale for each row.

This pattern holds across other regions (see Supplementary materials). Indeed, for each of the five largest health regions and each outbreak phase, the mean 90% interval width falls as one moves from Mixture, to belief imputation, to point imputation. By Cramér distance the Mixture is best in the increasing and declining phases, so sharper intervals are paid for with a loss of fidelity to the full-information *R*_*t*_ distribution, while in the inflecting phase the options are indistinguishable.

The interval width depends on the outbreak phase as well as the filter option, but much of this dependence reflects incidence. All options give their widest intervals in the increasing phase, where incidence is lowest, and substantially narrower ones in the inflecting and declining phases. Across regions and phases the interval width tracks incidence closely, as expected from heteroscedastic Poisson noise [25]. Predictive log-likelihood shows the same pattern, being best where incidence is lowest, since likelihood scores of a single realised count are higher for lower counts. We therefore do not attribute these differences to the outbreak phase itself. Cramér distance is best in the inflecting phase, and both metrics rate the increasing phase better than the declining phase. One possible explanation for the latter is that the imputation draws on information shared across regions, which should be most useful when regional incidence curves are synchronised.

## 4. Discussion

We proposed the belief imputation filter, which fills reporting gaps in a region with pseudo-observations drawn from a customisable belief distribution informed by concurrent incidence in other regions, so that local *R*_*t*_ estimation continues during an outage. Across COVID-19 datasets from Texas, Quebec and Israel, the filter combined the strengths of two baselines. Forward projection of the last local estimate was, as expected, most accurate for very short outages, but degraded as the gap grew, while a global proxy tracked longer-term changes but was high-variance and often off-target for the affected region. Imputation outperformed projection in these COVID-19 datasets for outages longer than roughly three days by Cramér distance and five days by predictive likelihood, and a mixture moving from projection to imputation over the first week improved performance across all outage lengths.

Our method has limitations. It relies on the innate spatial correlations of epidemics among regions, so its accuracy depends on how concurrent regional epidemics are and on the quality of data from the regions used. Lags between regions in epidemic phase can produce unexpected phenomena [12], and in the absence of any correlation imputation is fundamentally impossible. The assumption of correlation is reflected in both theory and data [26], and so is reasonable, but it will not hold equally well in every epidemic. In our Quebec experiments, coverage of the held-out *R*_*t*_ was lowest in the declining phase. In two of the five regions (2403 and 2412) the held-out *R*_*t*_ lay above the interval at about half or more of the dropout steps there, meaning that the imputation anticipated a faster decline than occurred. One might expect better performance from choosing a high-quality subset of regions, since geographically close regions share mixing patterns and regions with similar recent dynamics are likely to keep resembling one another [14]. Surprisingly, those supposed advantages were minimal across datasets, and restricting the belief set gave no systematic benefit over using all available regions. We do not model inter-regional correlations explicitly, and instead let them enter through the belief set. Explicitly modelling spatial dependence, for example through geography or mobility, is a natural direction for future work. The benefit of imputation also depends on how synchronised regions are, which in turn depends on the pathogen and its transmission route. For example, a waterborne pathogen spreading along a river network would give a very different correlation structure from a respiratory infection, and the best belief set could differ accordingly.

Decisions made under uncertainty are difficult, and quantifying uncertainty is central to them [13], [27]. The modular options in Section 3.6 let a practitioner choose which uncertainties are propagated, at a cost in fidelity to the full-information estimate. Intervals widen rapidly once data stop arriving and can be wide enough to limit their use in decisions, particularly at low incidence. We evaluated outages of up to 10 days, but feeds can sometimes take weeks or months to return. We expect the estimate for longer outages to approach a locally rescaled global trend, losing any local departure from it, with errors accumulating through the infectiousness term.

In practice, our results suggest the following. For short gaps, up to about three days by Cramér distance, simple projection is hard to beat. For longer gaps, the tuned mixture is preferable, and the choice of uncertainty option should reflect the cost of under-coverage.

We assumed anomalies are obvious, local to one region and removable; small partial outages are not addressed. Our experiments use a COVID-19 generation time and COVID-19 incidence data from 2021, so specific conclusions, such as which set of regions is best for imputation, may differ for other pathogens. Because the method is disease-agnostic, we expect the same analysis can be run for a new disease, using its own generation time and data, to establish which choices work best. Tuning requires earlier data from the same outbreak, which is unavailable at its start. The imputation idea is not tied to the renewal model or EpiFilter. It could be combined with compartmental models [28] and the Poisson pseudo-observation distribution replaced with overdispersed alternatives [29]. In principle, the method could also be extended to estimation approaches that account for reporting delays [4], [7], [8] through use of an appropriately designed belief distribution. We see the method as plausibly most useful operationally during unfolding epidemics with strongly correlated regional dynamics, as for COVID-19, and heterogeneous data quality, such as settings with fewer surveillance resources, and potentially in federated surveillance systems if a feed failure can be treated as an effective dropout. For other pathogens, specific conclusions, such as the best imputation set, may change, but the method can be applied in the same way.

## Data Availability

Code, data and cached results that reproduce every figure in this paper are available at https://github.com/Michael-Whitehouse/Rtbeliefimputation. The repository includes the EpiFilter-based implementation of the belief imputation filter and the scripts for all experiments, together with a README describing how to regenerate the figures and results.

## Acknowledgements and disclaimers

The authors thank the Epistorm collabathon (https://www.epistorm.org/rt-estimate-collabathon) for supporting discussions that seeded the ideas underlying this paper. The authors also acknowledge Sam Abbott for helpful discussions during project conceptualisation. K.V.P is supported by a Senior AI+ fellowship at King’s College London. M.W. and K.V.P and funded by the MRC Centre for Global Infectious Disease Analysis (Reference: MR/X020258/1), through the UK Medical Research Council. This UK-funded grant is carried out in the frame of the Global Health EDCTP3 Joint Undertaking.

The findings and conclusions of this report are those of the authors and do not necessarily represent the official position of the Centers for Disease Control and Prevention (CDC).

## Notes

### Competing Interest Statement

The authors have declared no competing interest.

### Author Declarations

This study used only publicly available, aggregated (county, health-region or city-level) daily COVID-19 case counts from the New York Times COVID-19 data repository, Open COVID-19 Canada, and the Israeli Ministry of Health dashboard. No individual-level or identifiable data were used and no participants were recruited, so ethics committee/IRB review was not required.

