## Supplementary material for "Resilient R_t_ estimation during persistent reporting gaps"

### Supplementary Materials for: Resilient $\mathbf{R_t}$ estimation during persistent reporting gaps



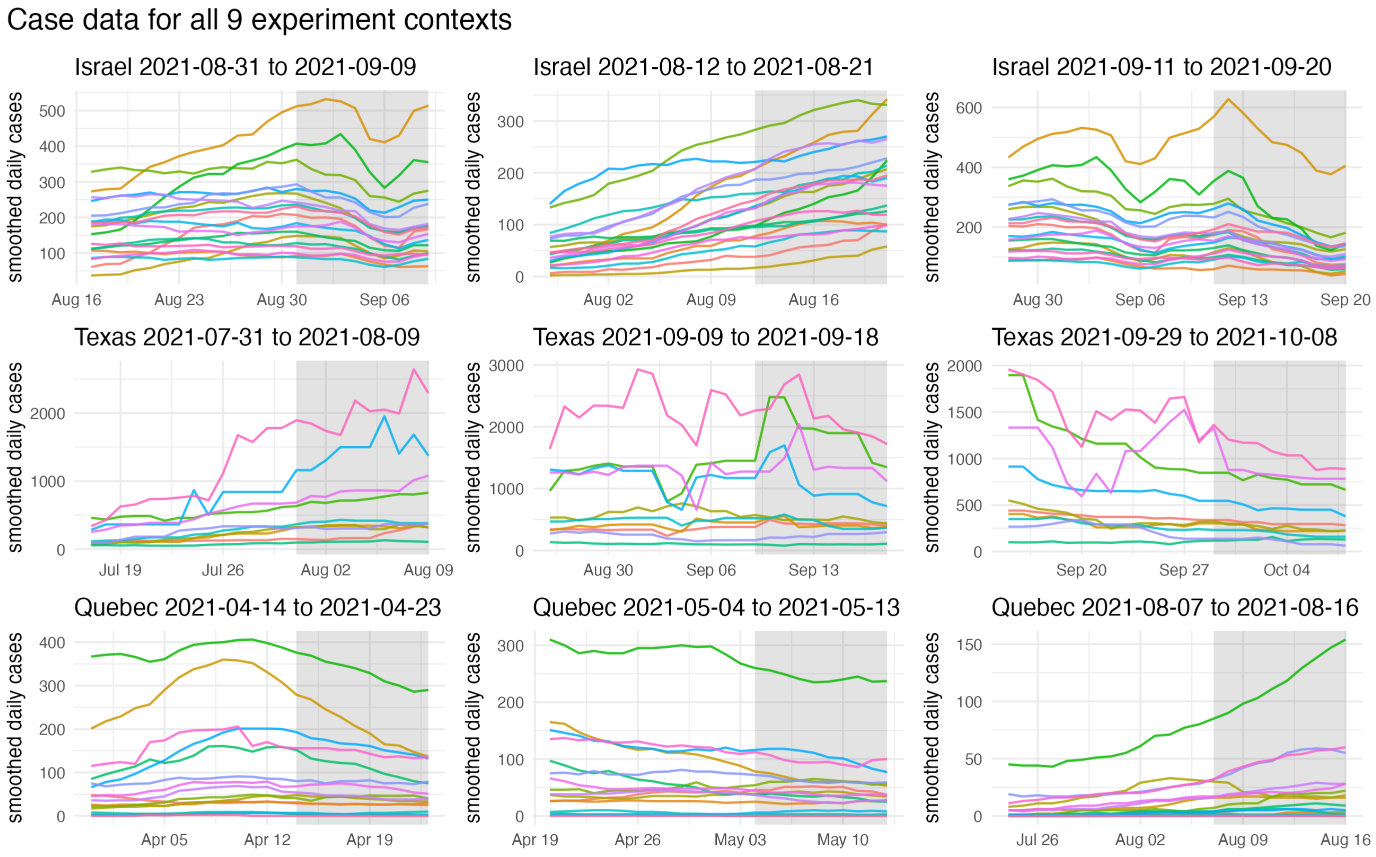


**Figure 1.** Case data for all 9 experiment contexts. Each panel shows the 7-day rolling-mean daily case count for every region/county/city in one context (coloured by region), covering the 14 days of history before dropout plus the 10-day dropout window itself (shaded grey), which is also given as the panel title's date range.

| $h$ | Projection | Imputation | Global |
| --- | --- | --- | --- |
| 1 | 0.366 | 1.52 | 6.78 |
| 2 | 1.33 | 2.19 | 6.88 |
| 3 | 1.75 | 2.38 | 6.85 |
| 4 | 2.12 | 2.46 | 6.91 |
| 5 | 2.16 | 2.53 | 7.34 |
| 6 | 2.55 | 2.53 | 7.21 |
| 7 | 2.77 | 2.55 | 7.24 |
| 8 | 2.73 | 2.13 | 6.85 |
| 9 | 2.51 | 2.45 | 7.00 |
| 10 | 2.50 | 2.76 | 7.26 |

**Table 1.** Variance of the Cramér distance by dropout length $h$, pooled across all 9 experiment contexts, for Projection, Imputation, and Global.

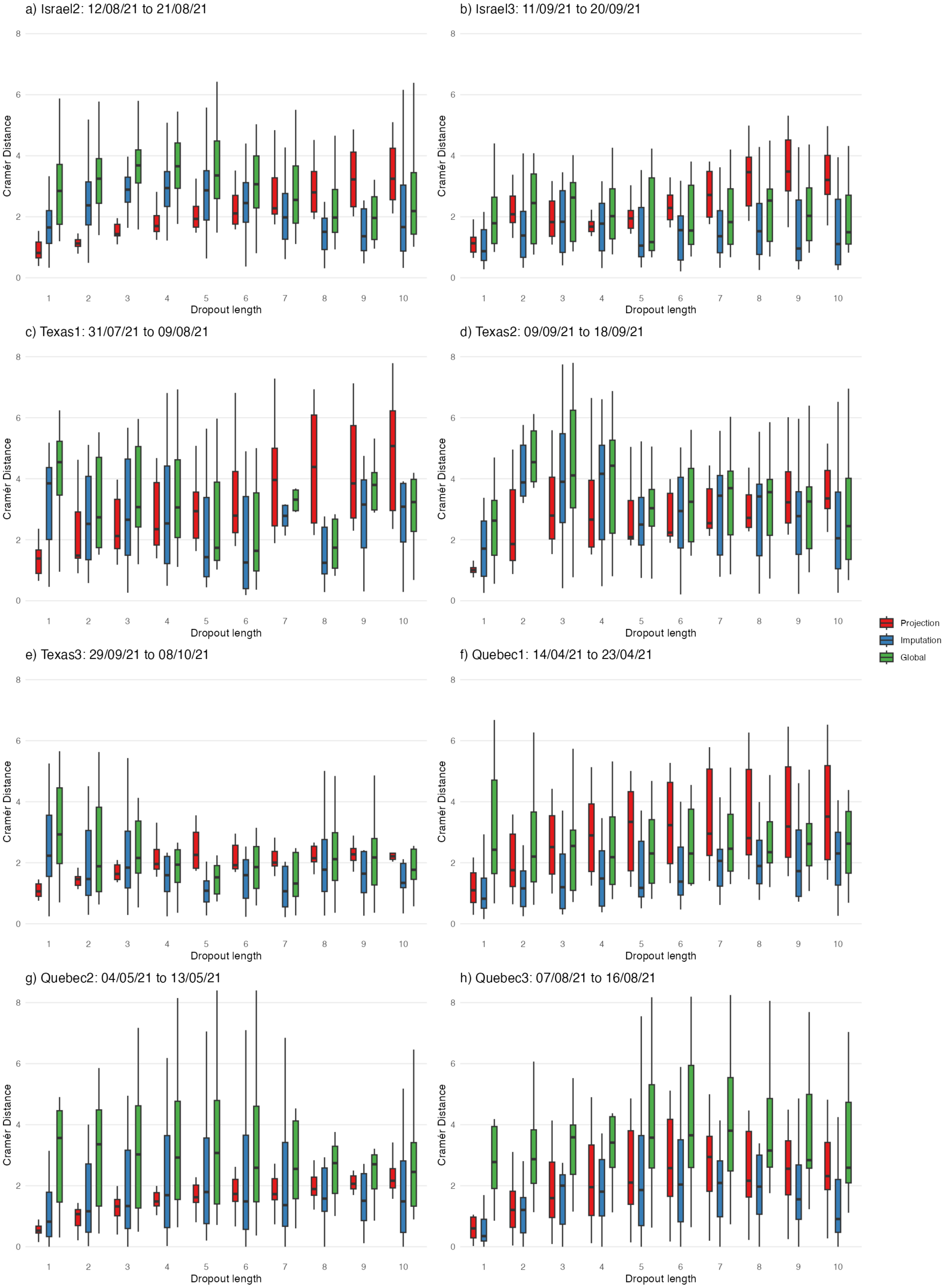


**Figure 2.** Disaggregated boxplots of Cramér distance for the 8 contexts not shown in Figure **??**(a) (every context except Israel1), comparing Projection, Imputation, and Global across dropout lengths $h = 1, \ldots, 10$. Panel titles give the context and its dropout window date range; boxes show median, interquartile range, and whiskers to 95% quantiles, as in Figure **??**.

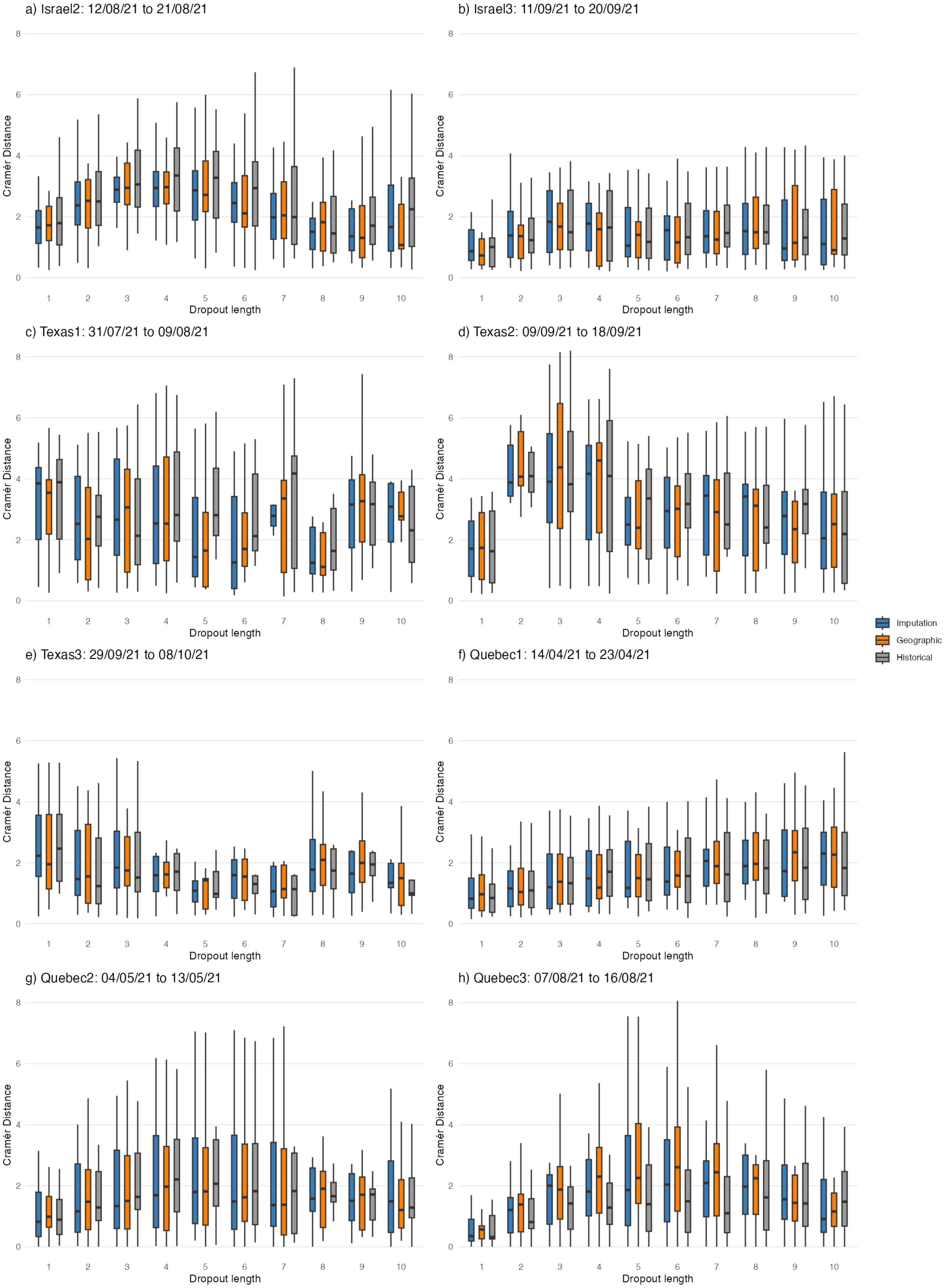


**Figure 3.** Disaggregated boxplots of Cramér distance for the 8 contexts not shown in Figure **??**(a), comparing Imputation, Geographic, and Historical across dropout lengths $h = 1, \ldots, 10$. Same panel format as Figure **??**.

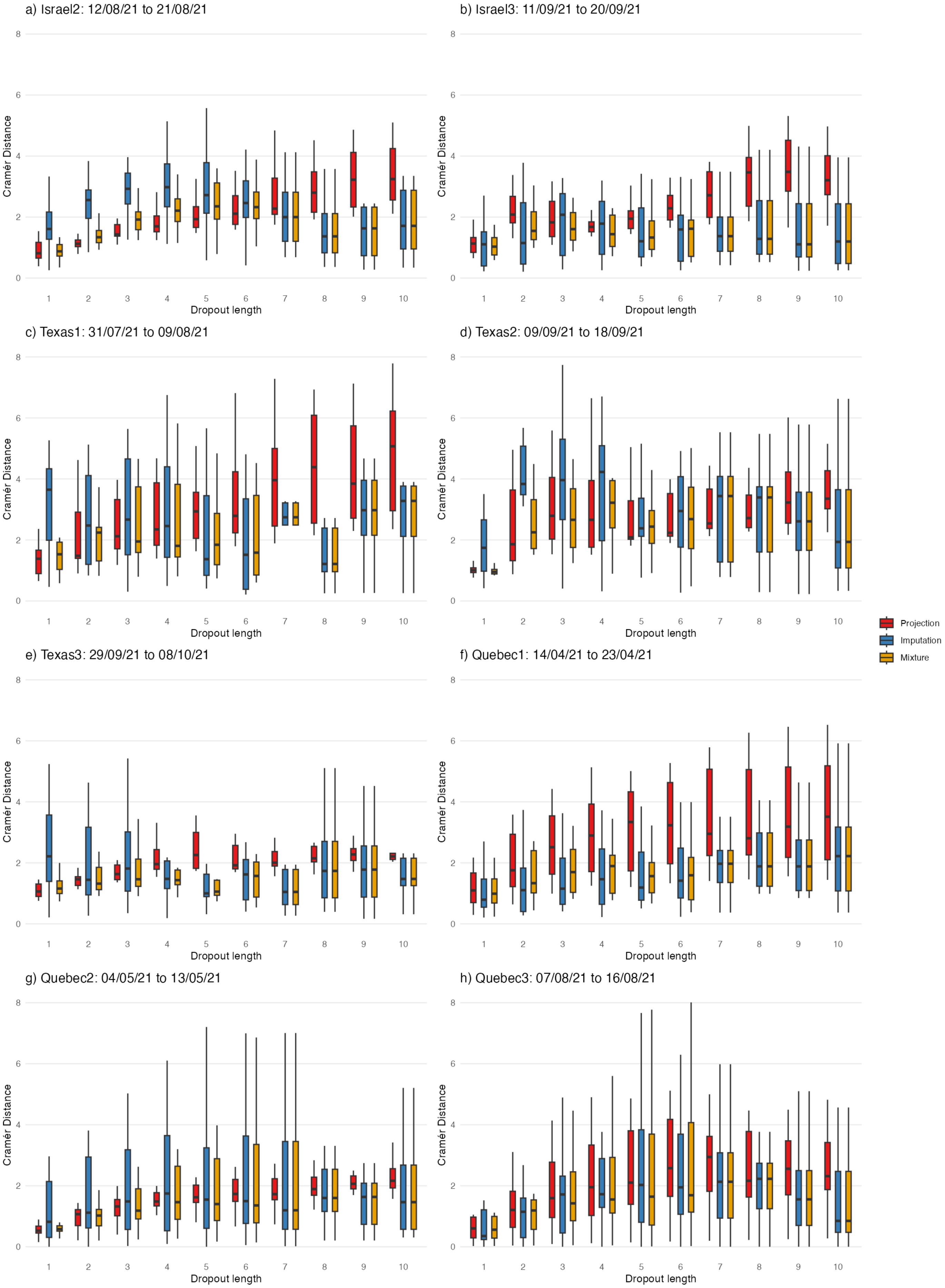



**Figure 4.** Disaggregated boxplots of Cramér distance for the 8 contexts not shown in Figure **??**(a), comparing Projection, Imputation, and the Mixture method ($\alpha_0 = 1, \alpha_1 = 0, h^\star = 7$) across dropout lengths $h = 1, \ldots, 10$. Same panel format as Figure **??**.

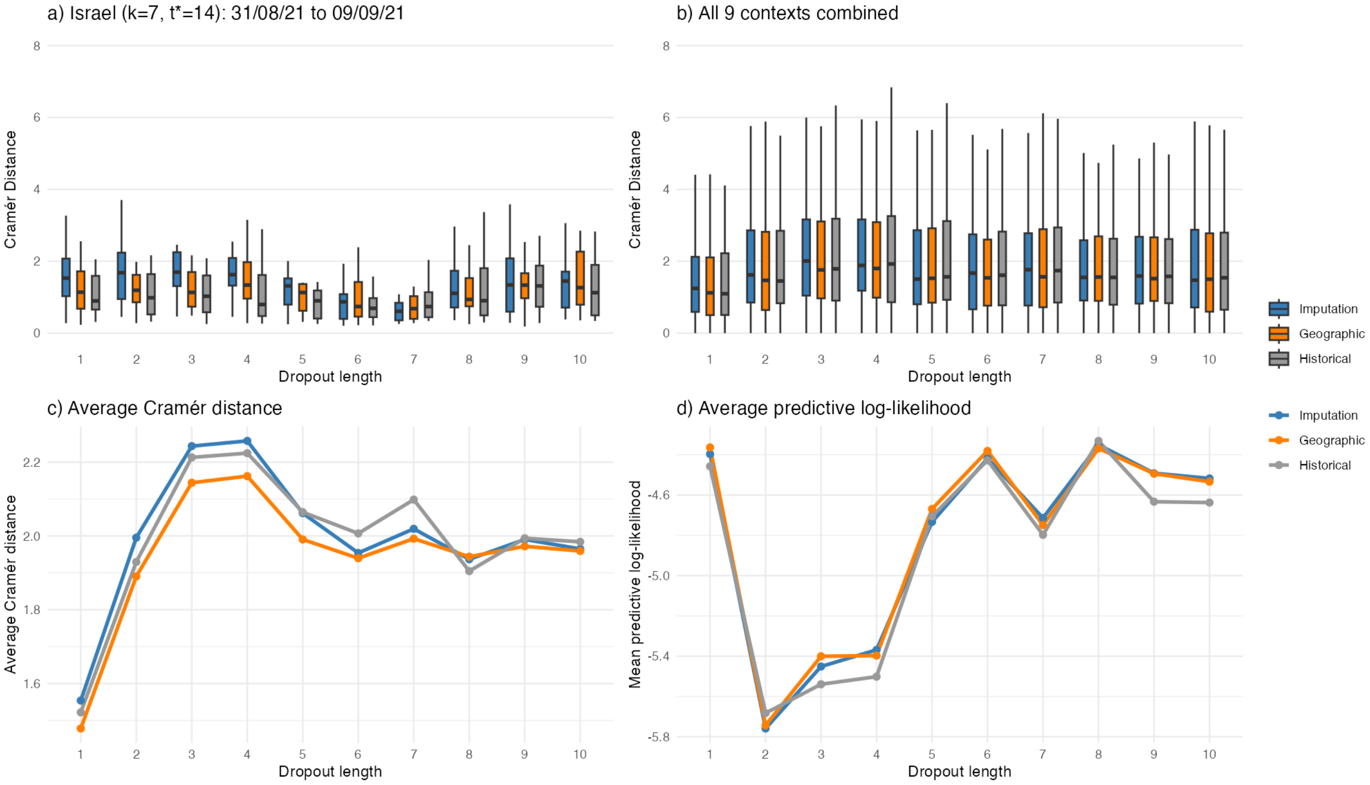


**Figure 5.** Sensitivity of the belief-set comparison in Figure **??** to a larger neighbourhood size, $k = 7$ and $t^* = 14$ (cf. the default $k = 5$, $t^* = 7$). Panels (a-b) show box plots of Cramér distance across dropout lengths $h = 1, \ldots, 10$, comparing Imputation, Geographic, and Historical at this setting. Panel (a): Israel dataset [1] ($p = 19$ regions); panel (b): all 9 contexts pooled (135 region-dropout scenarios). Panels (c-d) show the corresponding mean Cramér distance and mean predictive log-likelihood (Section **??**) across all 135 scenarios.

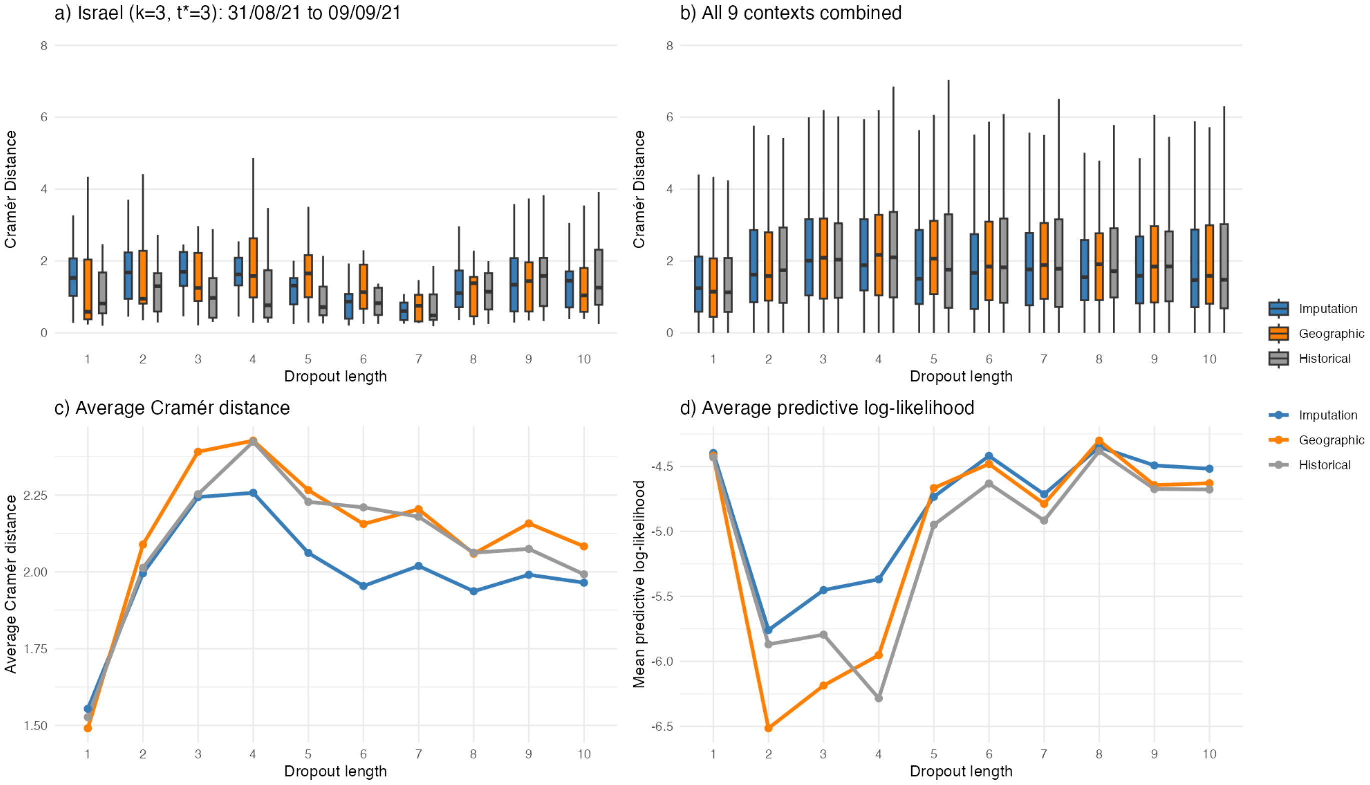


**Figure 6.** Sensitivity of the belief-set comparison in Figure **??** to a smaller neighbourhood size, $k = 3$ and $t^* = 3$ (cf. the default $k = 5$, $t^* = 7$). Panels (a-b) show box plots of Cramér distance across dropout lengths $h = 1, \ldots, 10$, comparing Imputation, Geographic, and Historical at this setting. Panel (a): Israel dataset [1] ($p = 19$ regions); panel (b): all 9 contexts pooled (135 region-dropout scenarios). Panels (c-d) show the corresponding mean Cramér distance and mean predictive log-likelihood (Section **??**) across all 135 scenarios.

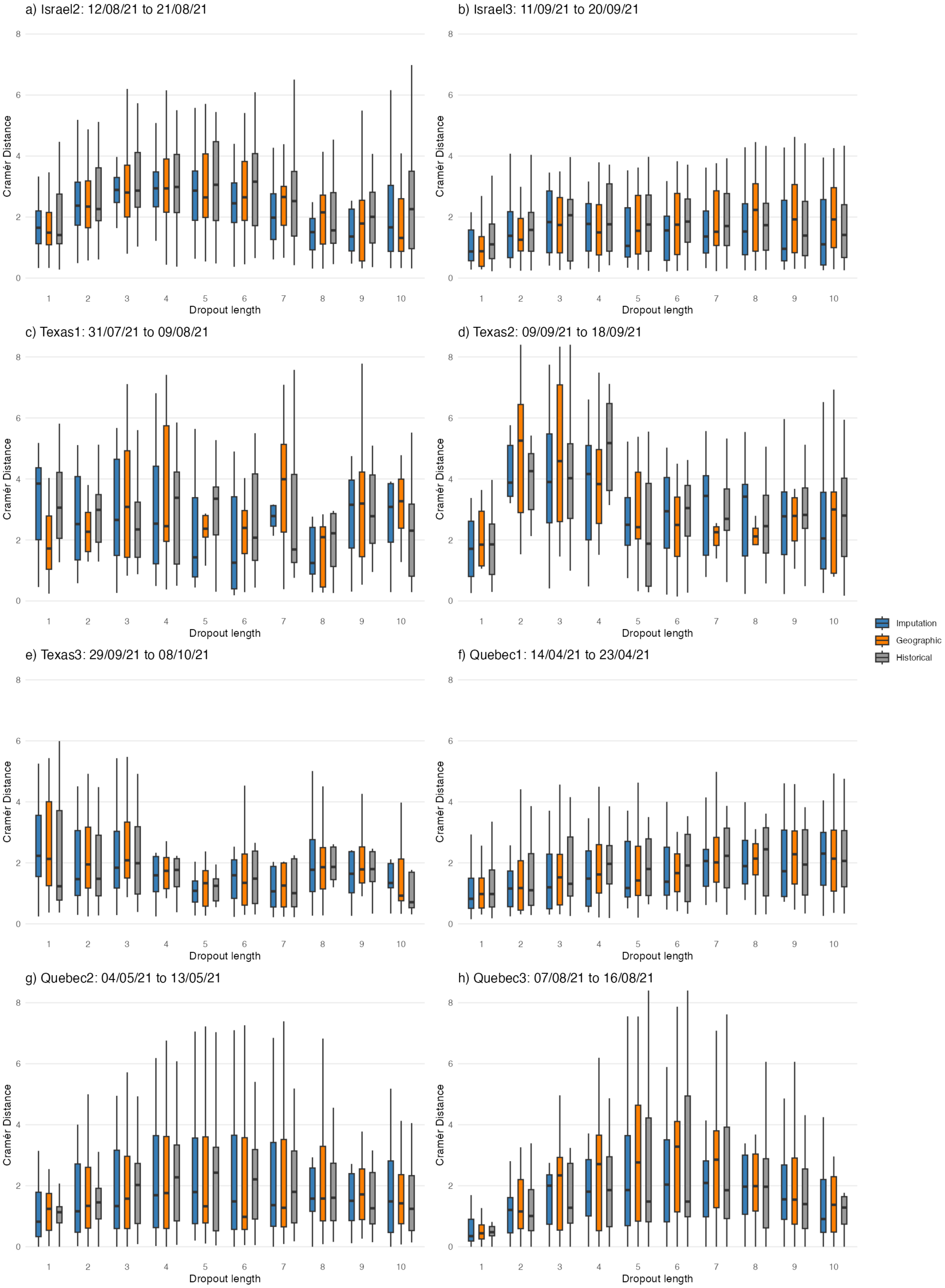


**Figure 7.** Disaggregated boxplots of Cramér distance for the 8 contexts not shown in the $k = 3$, $t^* = 3$ sensitivity figure, comparing Imputation, Geographic, and Historical under this smaller belief-set size. Same panel format as the main sensitivity figure.

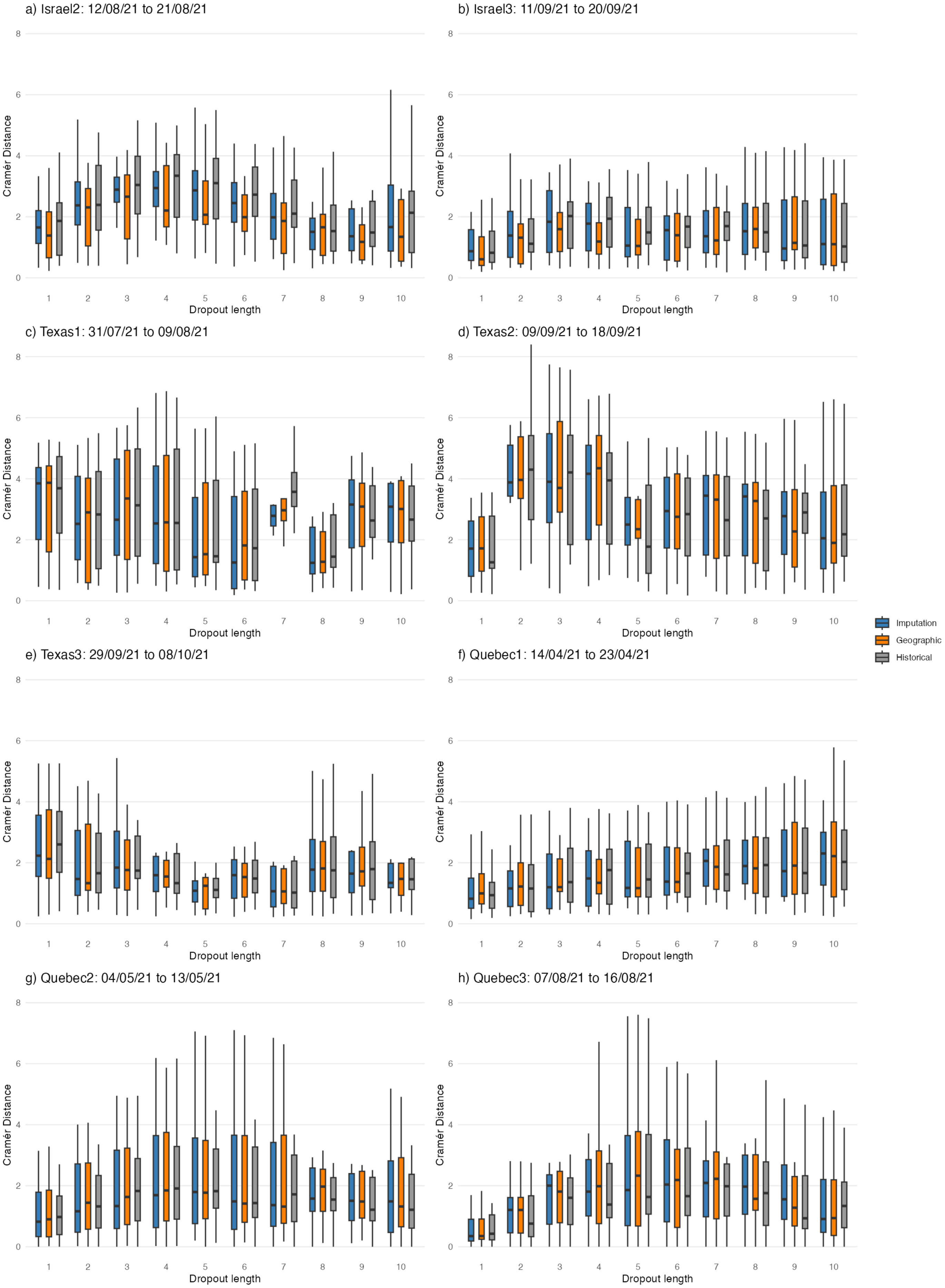



**Figure 8.** Disaggregated boxplots of Cramér distance for the 8 contexts not shown in the $k = 7$, $t^* = 14$ sensitivity figure, comparing Imputation, Geographic, and Historical under this larger belief-set size. Same panel format as the main sensitivity figure.

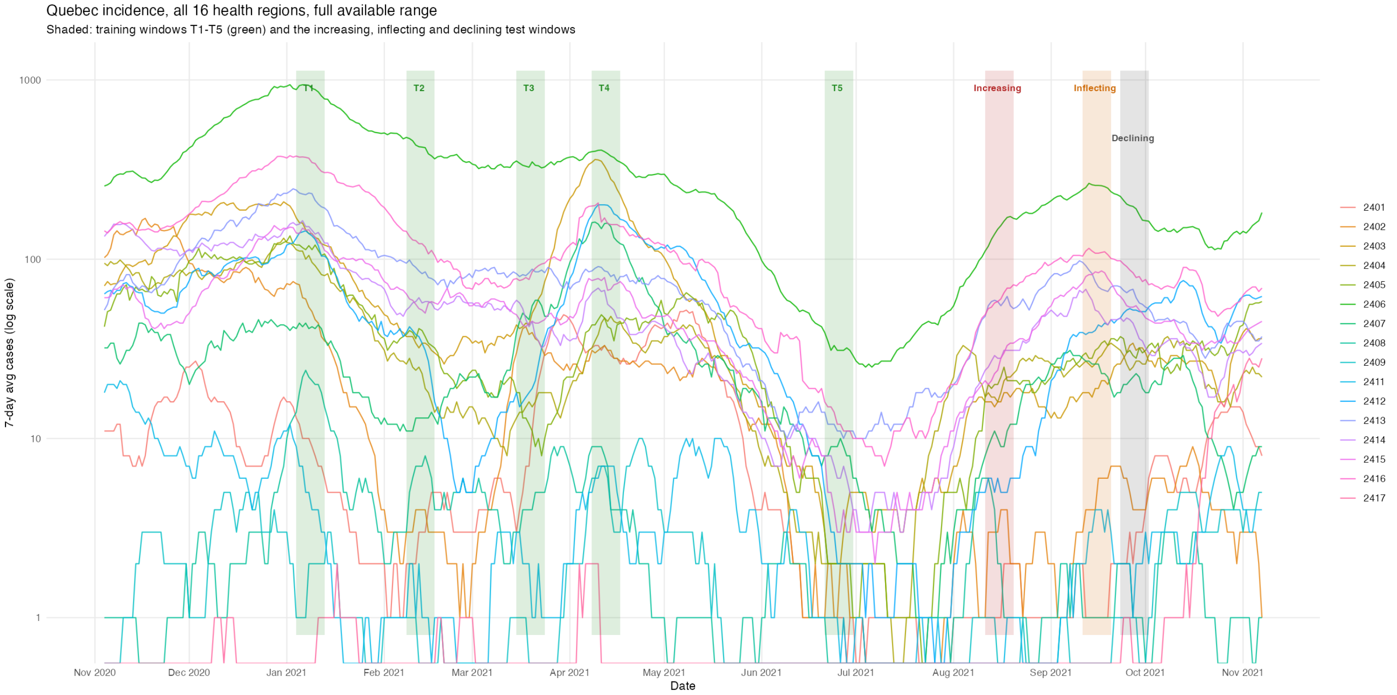


**Figure 9.** Seven-day average incidence (log scale) in all 16 Quebec health regions, with the five training windows (T1–T5, green) and the increasing, inflecting and declining test windows shaded.

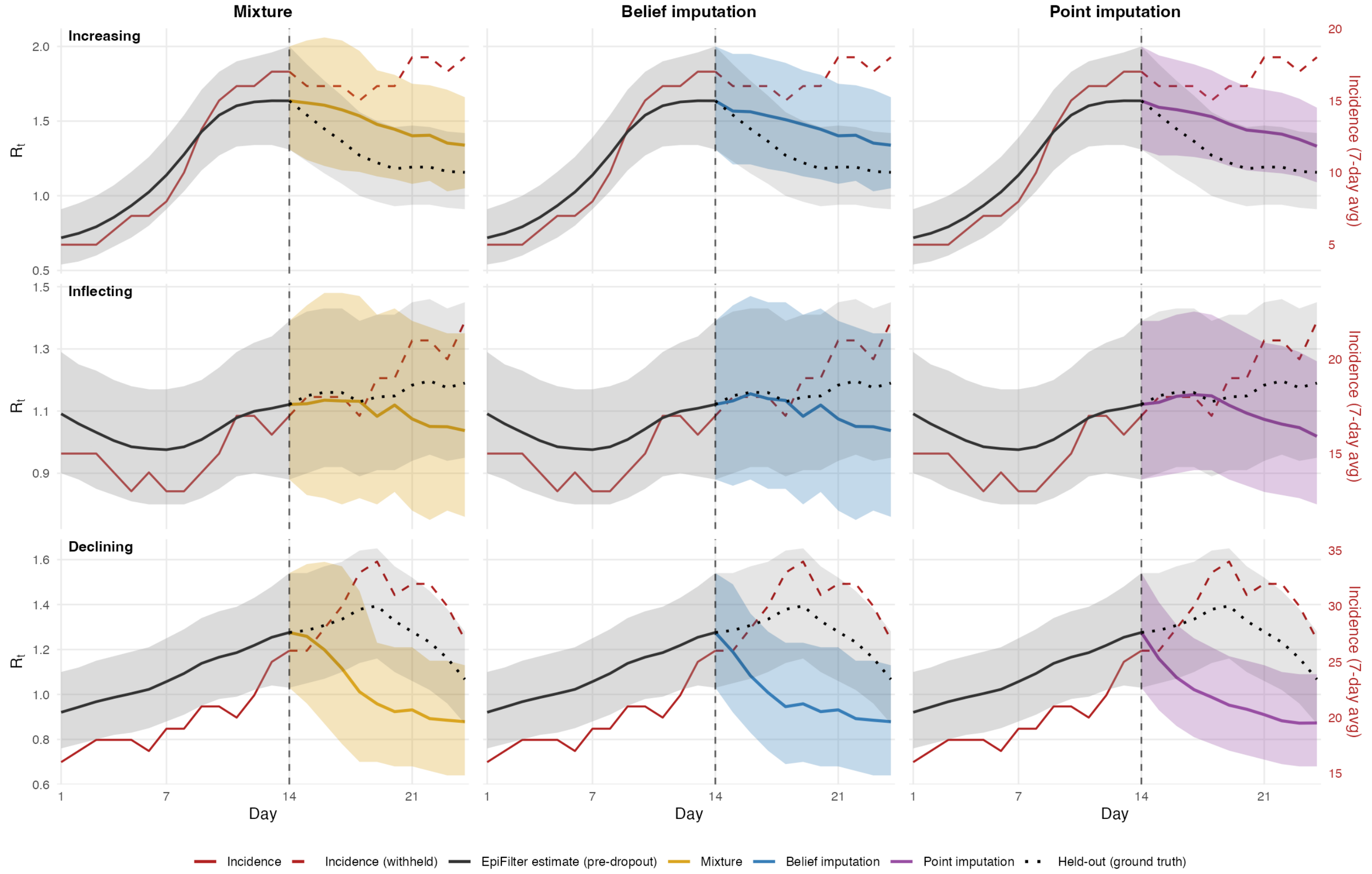


**Figure 10.** As Figure **??**, for health region 2403.

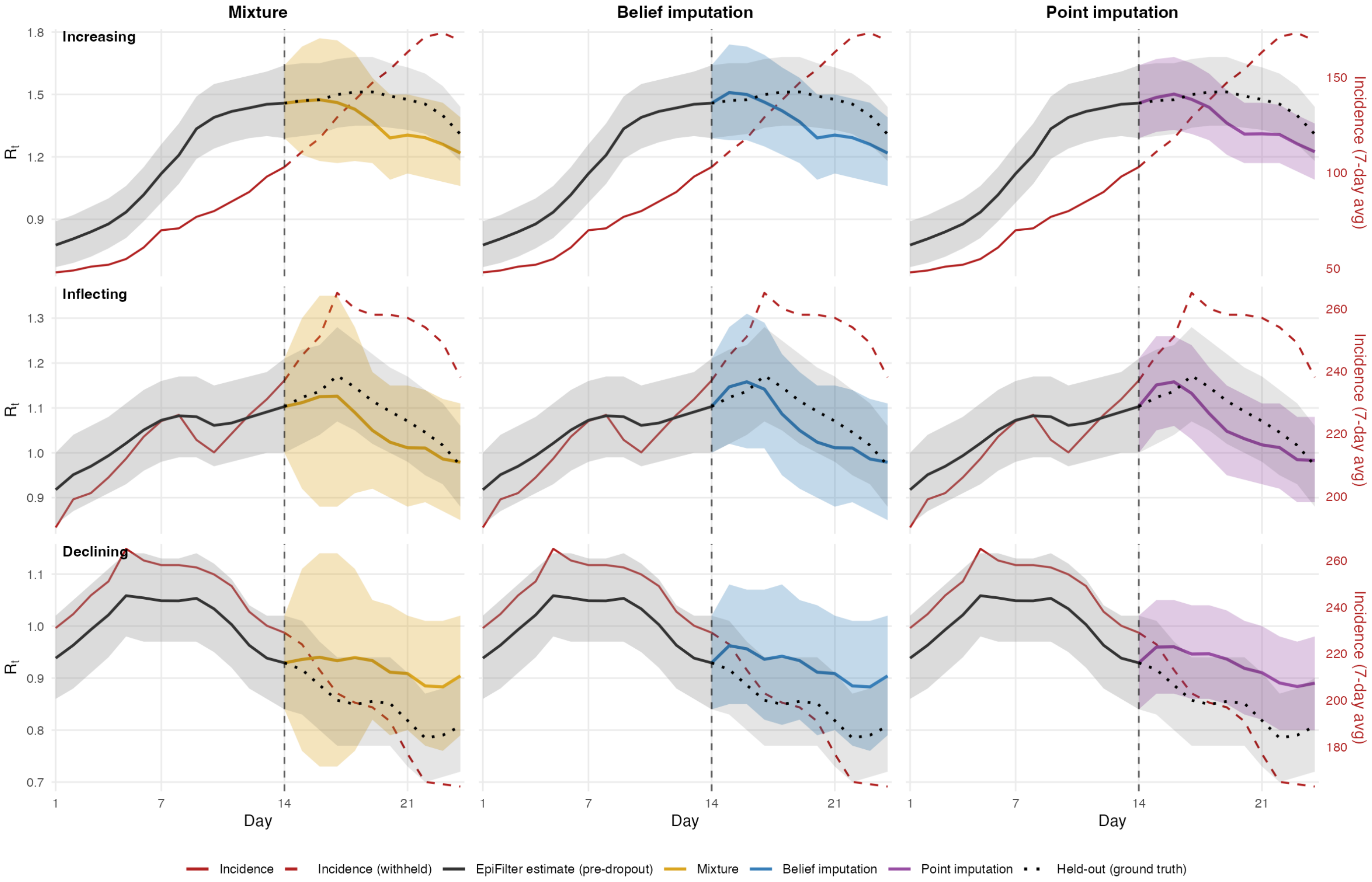


**Figure 11.** As Figure **??**, for health region 2406.

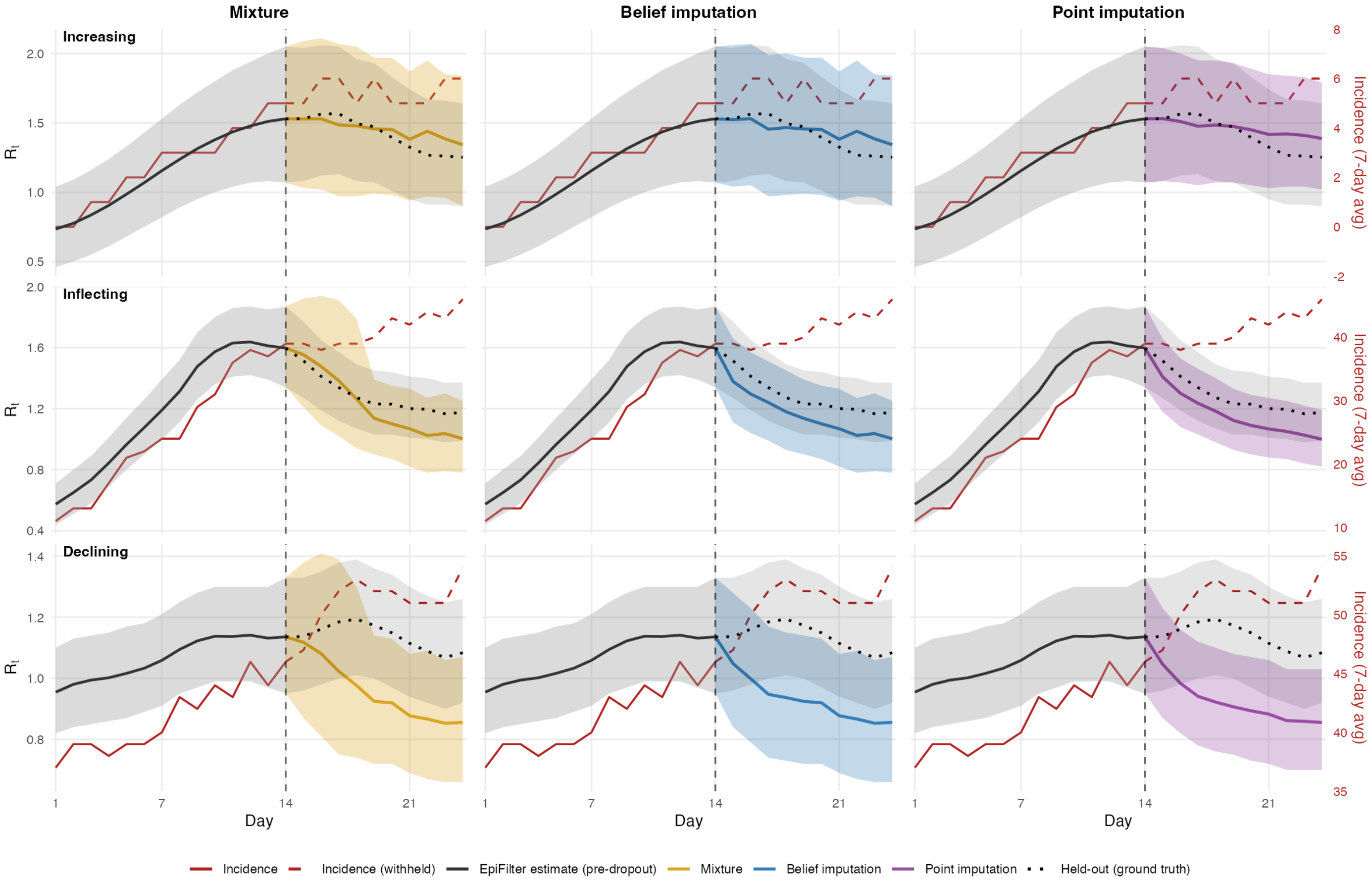


**Figure 12.** As Figure **??**, for health region 2412.

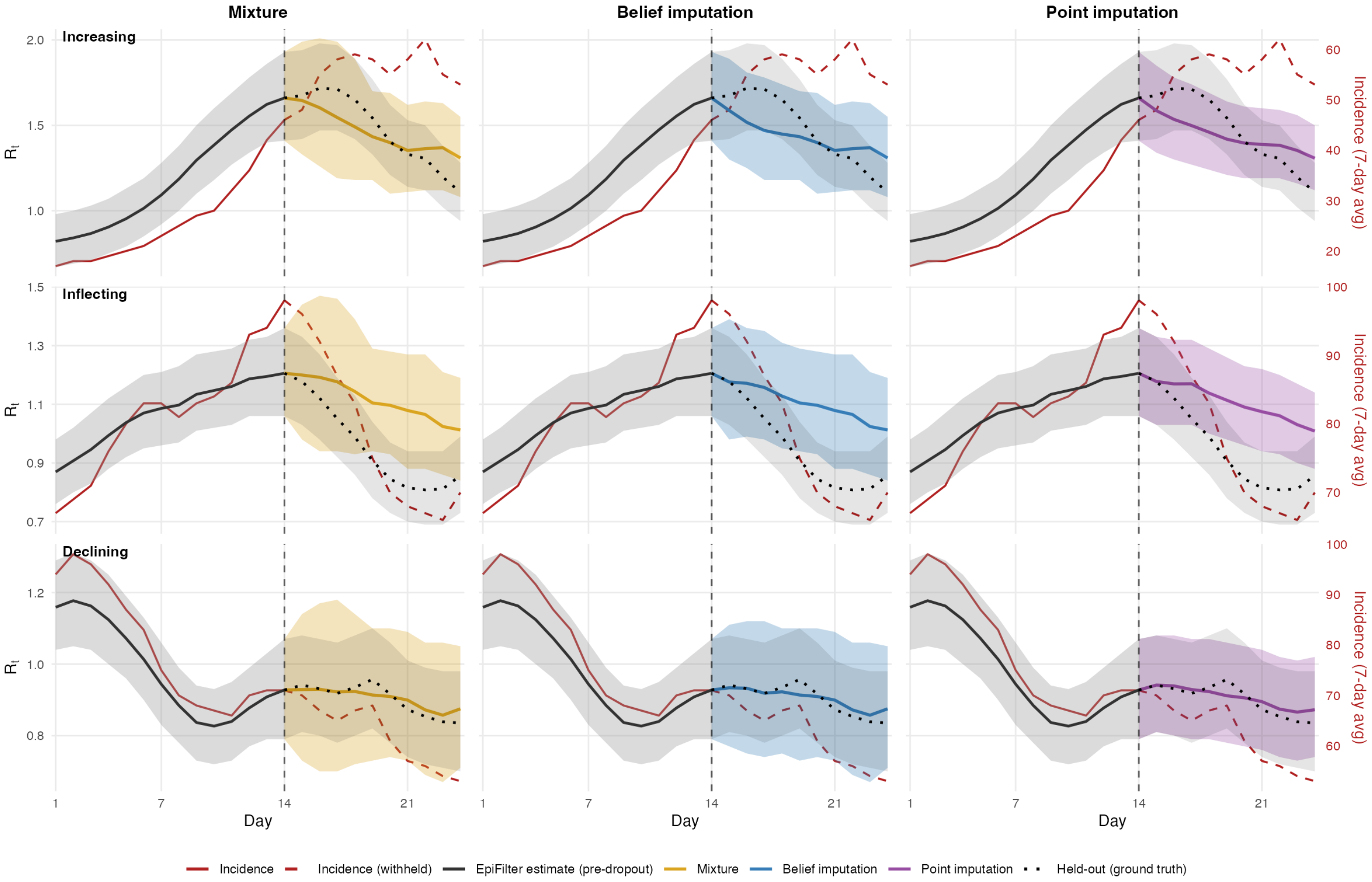


**Figure 13.** As Figure **??**, for health region 2413.

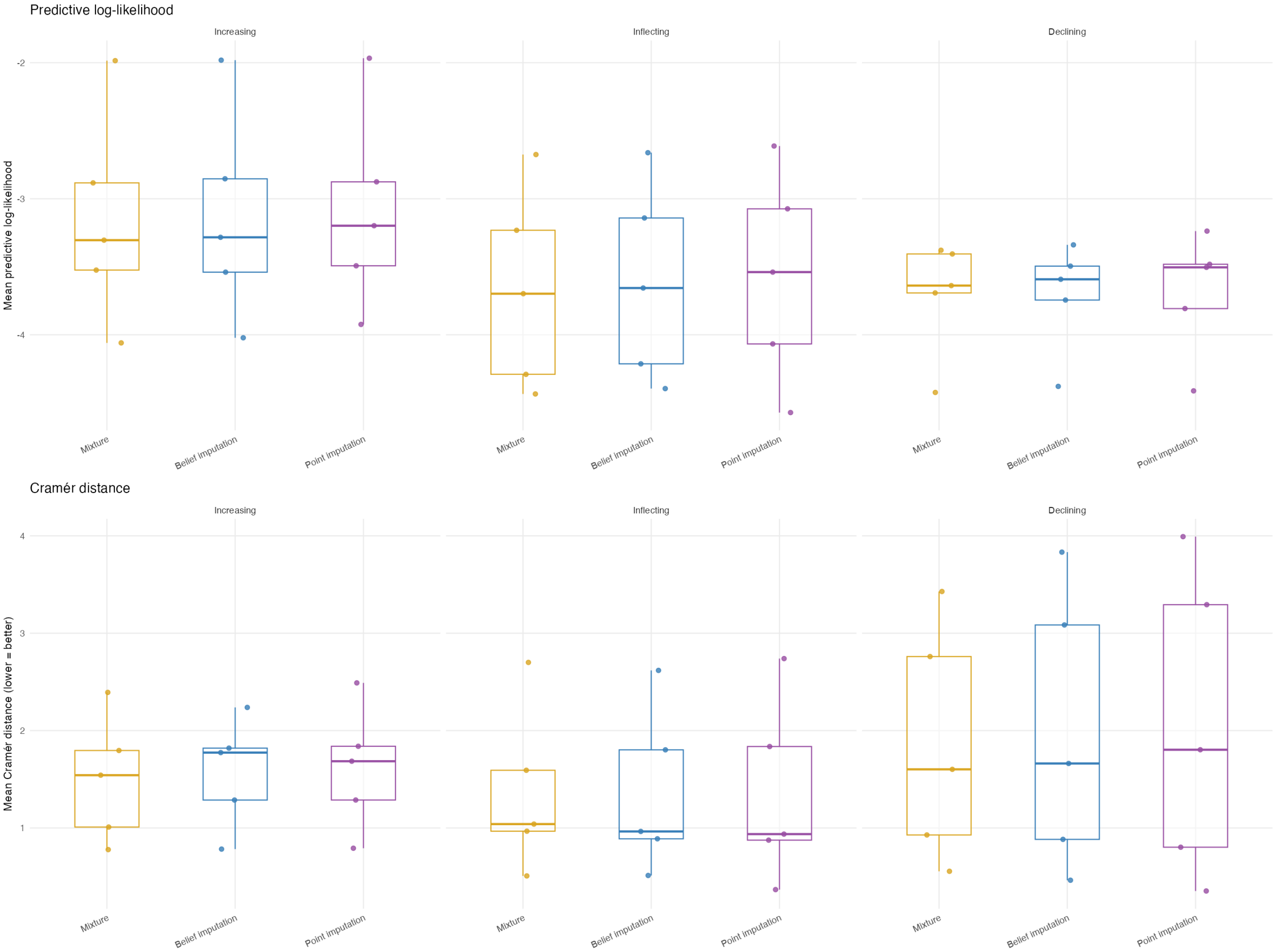



**Figure 14.** Mean predictive log-likelihood (top) and mean Cramér distance (bottom) for each option in each outbreak phase, with one point per health region (five largest regions) and means taken over dropout lengths 1–10.
